# Light ME Up: A single-arm open-label feasibility study assessing photobiomodulation (PBM) therapy for Myalgic Encephalomyelitis (ME)

**DOI:** 10.64898/2026.12.14.26370427

**Authors:** Katharine A. Seton, Rosie Young, Andrew J. Atkin, Sarah Phillips, Kristian Sommerfelt, Alexandra Hendry, George M. Savva, Antonietta Hayhoe, Simon R. Carding

## Abstract

**Background:** Myalgic Encephalomyelitis/Chronic Fatigue Syndrome (ME/CFS) is a debilitating multisystem disorder characterised by impaired energy metabolism and mitochondrial function. Photobiomodulation (PBM) therapy can modulate mitochondrial function and cellular metabolism and may have therapeutic potential in ME/CFS. We assessed the acceptability, adherence and safety of home-based PBM, and the feasibility of remotely administered outcome measures.

**Methods:** This single-arm, open-label, fully decentralised study, enrolled 29 adults with self-reported ME/CFS. Participants used a 670 nm red-light LED lamp for two minutes daily for 14 days, between 09:00-11:00. Primary outcomes were study acceptability (feedback questionnaire), adherence (treatment-day completion), safety (adverse events) and study completion rates. Exploratory outcomes, compared pre- and post-intervention, were functional capacity (FUNCAP27), symptom burden, accelerometery-measured activity, cognitive performance and sleep diaries.

**Results:** Twenty-one of 29 participants (72%) completed all study activities, and 69% completed all 14 treatment days. Two mild, self-resolving adverse events were reported. All feedback questionnaire respondents (n=21) were willing to use the lamp again, although more than half reported difficulties with the 09:00-11:00 window. Remote procedures were generally well accepted, 89% preferred unsupervised remote consent and 90% found the website user-friendly. Cognitive test completion was high, but 52% reported symptom exacerbation. Eighty six percent attempted seven days of sleep diaries, although approximately half reported difficulties.

In exploratory analyses small statistically significant changes were observed in FUNCAP27 (b=0.32, p=0.021, d=0.26, CI: 0.063 to 0.576), symptom burden (b=-0.29, p=0.037, d=-0.37, CI: −0.549 to 0.029) and simple reaction time (b_log-link_=-0.15, p=0.028). These responses were driven by a subset of the study population rather than universally.

**Conclusions:** Home-based recruitment, intervention and complex outcome ascertainment is feasible in this population including some participants with severe ME/CFS. Challenges with fatigue induced by outcome assessments highlight the need to carefully manage and account for participant burden. Exploratory findings suggest possible improvements in functional capacity, symptoms and processing speed in a subset of individuals; these require confirmation given the absence of a control group. These findings support a larger, appropriately powered controlled trial of PBM efficacy in ME/CFS.

**Trial registration:** Registry: ClinicalTrials.gov, TRN: NCT06145867, Registration date: 16 November 2023.

## Introduction

Myalgic encephalomyelitis/chronic fatigue syndrome (ME/CFS) is a chronic, debilitating, multisystem disease for which there are currently no treatments or cure [1]. ME/CFS affects more than 400,000 individuals in the UK alone [2], with a global pooled prevalence estimated at 0.89% [3]. Although its underlying pathophysiology remains incompletely understood, several biological abnormalities have been implicated, including mitochondrial dysfunction, immune dysregulation, vascular dysfunction and neuroinflammation [4–6]. A hallmark symptom of ME/CFS is post-exertional malaise (PEM) characterised by prolonged fatigue and disproportionate worsening of symptoms following physical, cognitive or emotional exertion. Other reported symptoms reflect dysfunction across multiple physiological systems and include sleep disturbances, cognitive difficulties, orthostatic intolerance, muscle pain and headaches [7, 8].

ME/CFS can result in profound functional impairment, with an estimated 25.7% of individuals being house- or bed-bound [9]. Long term prognosis is poor, with full recovery reported in fewer than 5% of sufferers [10]. Despite the substantial disease burden and impact on quality of life, current management focuses primarily on symptom alleviation and pacing [1], highlighting the urgent need for effective therapeutic interventions.

Alterations in mitochondrial function and cellular energy metabolism and elevated levels of oxidative stress have been widely reported in ME/CFS [11]. These include reduced ATP synthesis and altered mitochondrial respiration and membrane potential [12–14]. Disturbances in metabolic pathways, including glycolysis and pyruvate metabolism, have also been identified, alongside increased markers of oxidative stress [15–17]. However, findings vary across studies, tissues and cell populations and the contribution of mitochondrial dysfunction in ME/CFS pathology remains unclear [18].

Photobiomodulation (PBM), or low-level light therapy (LLLT), is a non-invasive form of phototherapy that uses low-intensity light to modulate cellular and physiological processes [19, 20]. PBM typically uses non-ionising light in the red (600-700nm) and near infrared (780-1100nm) regions of the electromagnetic spectrum [21]. Specific PBM devices have received authorisation from the US Food and Drug Administration (FDA) for clinical implications including adjunctive pain therapy and androgenetic alopecia. The primary proposed mechanism of PBM is the absorption of light by cytochrome c oxidase (CCO), Complex IV of the mitochondrial electron transport chain, which ultimately drives adenosine triphosphate (ATP) synthesis during oxidative phosphorylation. Preclinical studies have demonstrated increased CCO activity and ATP production following PBM in experimental models [22, 23]. Studies in healthy human volunteers have also reported increased oxidised CCO concentrations and cerebral ATP synthase flux following PBM, providing further evidence of its effects on mitochondrial metabolism[24, 25].

PBM has also been reported to modulate oxidative stress, immune and inflammatory responses, vascular function and neuronal activity, including improvements in blood flow and neuroinflammation [26, 27]. Furthermore, randomised controlled trials in healthy individuals and clinical populations with symptoms overlapping those of ME/CFS, including fibromyalgia, have reported improved fatigue, cognition, sleep and pain following PBM [27–31]. Preliminary evidence from uncontrolled studies has also suggested potential benefits of PBM in individuals with idiopathic chronic fatigue [31].

Conducting clinical research in people with ME/CFS presents several challenges, particularly due to PEM, orthostatic intolerance and substantial functional limitations. Travelling to research facilities and completing study assessments may exacerbate symptoms, limiting participation particularly among those with severe or very severe disease [1, 32]. Decentralised study designs involving home-based interventions and remote outcome assessments may help reduce some of these barriers [33, 34]. However, the feasibility and acceptability of these approaches in people with ME/CFS, particularly in the context of clinical trials, has not yet been evaluated.

Given its proposed biological mechanisms and potential relevance to ME/CFS symptoms, PBM may offer a therapeutic approach. This decentralised, single-arm feasibility study assessed the acceptability, adherence and safety of self-administered PBM in participants homes, alongside the feasibility of remotely assessing functional capacity, cognitive function, physical activity and sleep. The feasibility of these assessments was evaluated through participant completion rates, data completeness and participant feedback, while exploratory analyses examined changes in outcomes following the intervention.

## Methods

### Study design

Ethical approval for this study was provided by the University of East Anglia Faculty of Medicine and Health Sciences Research Ethics Subcommittee (application number: ETH2223-2090), registered on ClinicalTrials.gov (ID: NCT06145867) and conducted in accordance with the principles of the Declaration of Helsinki. Participant-facing materials were reviewed by the Quadram Institute Bioscience ME/CFS Patient and Public Involvement Group.

This was a fully decentralised, open-label, single arm feasibility study. The trial took approximately nine weeks for each participant to complete (Figure 1); outcomes measures were collected at weeks 1-3 and 6-8 with daily PBM administration occurring during weeks 4-5. A feedback questionnaire was completed in week 9. All data collection was online using Mantal [35], an academic clinical research management platform, unless otherwise stated. Study SMS notifications were automatically sent to participants through the Mantal platform. SMS notifications included daily reminders for participants to complete study activities and to return equipment to the research team. All equipment was posted to participants by Tracked-24 delivery through the UK Royal Mail service. Participants had the option to request Royal Mail home collection to return study equipment.

**Figure 1.**
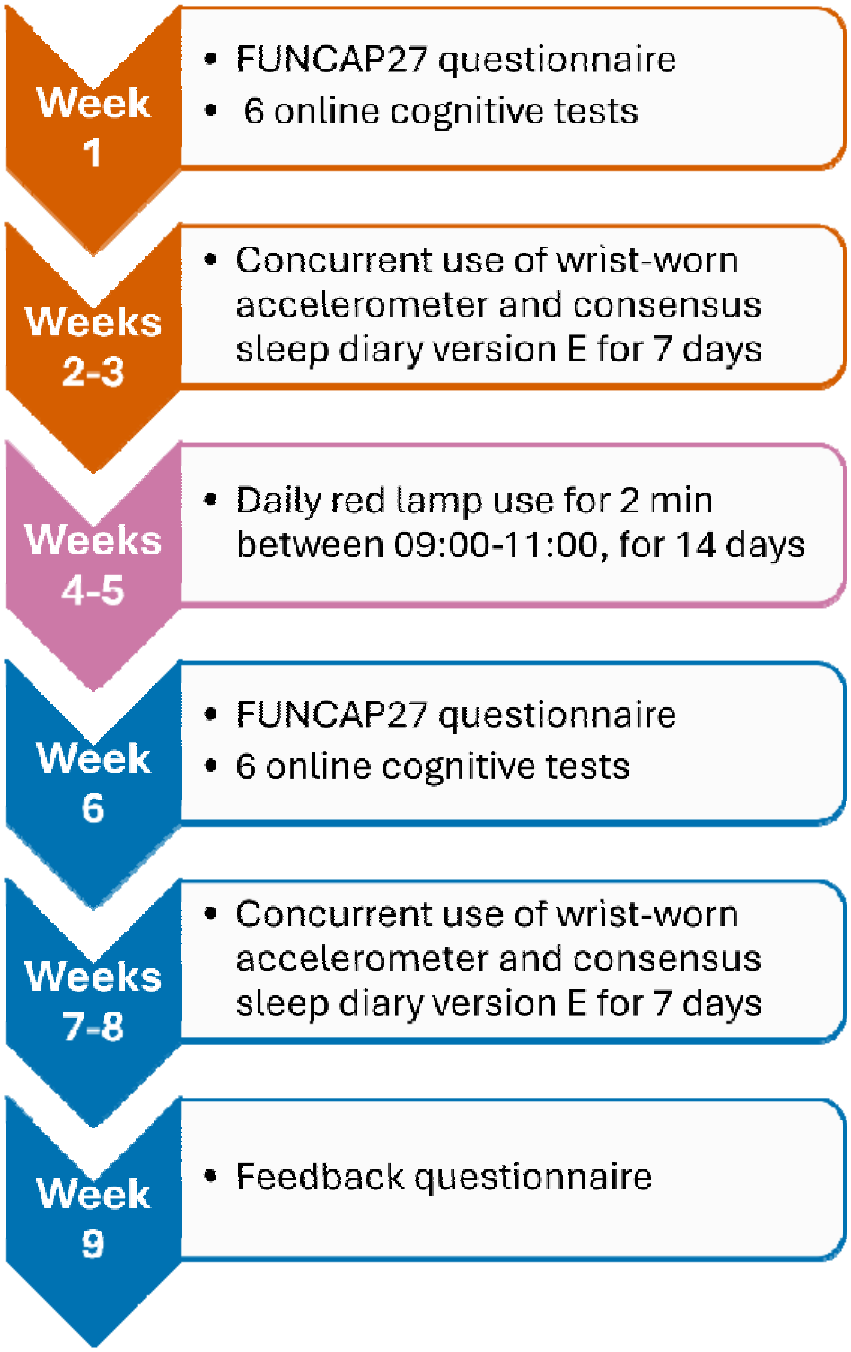
Light ME Up Study Design

### Participants

The target sample size for this study was 25 participants. The study was advertised through the UK charity Invest in ME Research newsletter. Potential participants were invited to sign up to the study and were recruited on a first come, first served basis. Registration was closed once the target sample size was exceeded. Following informed consent, participant eligibility was assessed using a screening questionnaire. Eligibility criteria were a self-reported clinical diagnosis of ME/CFS, be age ≥18 years, resident in the UK, access to an iPad, tablet, laptop or desktop computer, and availability to complete all study activities at the designated timepoints. Exclusion criteria included a diagnosis of an unrelated illness with fatigue as a core symptom, neurodegenerative disorders, proliferative disease or skin infection; changes to medication or major dietary modifications within four weeks prior to enrolment; surgery requiring general anaesthesia or bone fractures or ligament injuries within the preceding six months; or current pregnancy.

Enrolled participants completed a questionnaire on demographics and clinical characteristics.

### Intervention

Participants were provided with an LBT-PAR38-40W 670nm red light lamp (Planet Lighting UK, UK), consisting of seven light-emitting diodes (LEDs) mounted behind a diffuser. The lamp had an emission spectrum of 664-688 nm (peak wavelength 670 nm), a nominal electrical power rating of 40W and a beam angle of 60°. The lamp was supplied with an E27 lamp holder with 3m electrical cable. Participants were instructed to position the lamp approximately 2m away from themselves and use it whilst wearing thin or no clothing for 2 minutes daily, between 09:00 and 11:00, for 14 consecutive days. A blackout sleep mask (Halo, Amazon UK) was also provided for participant comfort.

### Safety reporting

Participants reported adverse events to the research team using an online form on Mantal. All adverse events were reported to the medical advisor.

### Outcomes measures

Data were collected at baseline and after completion of the treatment intervention window (Figure1).

#### Functional capacity and symptom burden

Functional capacity was assessed using the 27-item functional capacity questionnaire (FUNCAP27), a validated, patient-reported outcome measure developed specifically for ME/CFS [36]. The questionnaire assesses functional capacity across eight domains: personal hygiene/basic functions, walking/movement, being upright, activities in the home, communication, activities outside the home, reactions to light and sound, and concentration. Each item is scored on a seven-point scale (0-6), with higher scores indicating greater functional capacity. The total score has previously been mapped to severity thresholds in a large (n=1263) validation cohort, with a mean (±SD) total score of 0.8 (±0.3) corresponding to very severe,1.7 (±0.8) to severe, 3.3 (±0.8) to moderate, 4.2 (±0.6) to mild, and 5.3 (±0.4) to better than mild [36].

An additional nine-item subscale was administered alongside FUNCAP27 and scored separately. The subscale assessed the extent to which common ME/CFS symptoms restricted activities of daily living, rated on a six-point scale (0-5), with lower scores indicating greater symptom burden.

FUNCAP27 and the cognitive assessment battery were administered sequentially through the Mantal platform, with participants given one week to complete both assessments. FUNCAP27 could be completed over multiple sittings, whereas the cognitive battery had to be completed in a single sitting. Participants could only access the cognitive battery after completing FUNCAP27. They were administered at baseline (week 1) and the week following the intervention (week 6).

#### Cognitive function

Cognitive function was assessed remotely using NeurOn (Neuropsychology Online, NeurOn Limited, UK), which participants accessed through Mantal. The cognitive battery comprised six tests administered in a fixed order: 1) simple reaction time (SRT), 2) word recognition (WR), 3) trail making test A (TMT-A), 4) trail making test B (TMT-B), 5) digit span backwards (DSB) and 6) fragmented letters (FL). These tests assessed processing speed, memory, attention, executive function and working memory.

Technical issues occasionally prevented participants from progressing through the cognitive battery. When these were reported, participants were reassigned the entire assessment sequence, requiring them to repeat FUNCAP27 before accessing the cognitive tests.

#### Fatigue ratings during cognitive testing

Immediately before and after each cognitive test participants were asked to rate their current level of fatigue on a 10-point scale (1 = worst fatigue ever experienced; 10 = no current fatigue) and indicate whether they felt able to progress to the next test. If they were unable to continue, the assessment battery was terminated.

#### Physical activity and sleep

Participants were instructed to wear a GENEActiv accelerometer (Activinsights Ltd., Kimbolton, UK) continuously on their non-dominant wrist for seven days beginning immediately upon arrival by post. Accelerometers were configured to record at a sampling frequency of 75 Hz for 10 days, starting the day after dispatch to account for postal transit time. As the first and final days of wear could contain partial recordings, full adherence was defined as 24 hours of wear on each of the six intervening days (days 2-7). During the seven-day recording period, participants completed morning and evening entries in the online consensus sleep diary, version E (CSD-E) [37], which captured sleep timing, duration, frequency and length of nighttime awakenings, and subjective sleep quality and satisfaction. Physical activity and sleep were measured at baseline (week 2 to 3) and approximately two-three weeks following the intervention (weeks 7 to 8).

#### Participant feedback

During week nine, participants completed an online, study-specific feedback questionnaire comprising multiple-choice and open-ended questions to assess the acceptability of study procedures, including the consent process, study website, study notifications, red light therapy, cognitive assessments, sleep diaries and activity monitoring.

### Data processing and statistical analyses

#### FUNCAP27 and symptom burden

Data was downloaded from the Mantal platform as CSV files. For participants with repeated assessments due to technical issues, the first FUNCAP27 response was retained for analysis.

The total FUNCAP27 score was calculated by averaging the average scores at each domain (A-H) [36]. For clarity of interpretation, symptom burden scores were inverted for presentation and analysis so that a higher score indicated a greater symptom burden on daily activities. The inverted symptom scores were then averaged across the nine items and modelled for change over time alongside the total FUNCAP27 score.

#### Activity Monitor

Raw accelerometer data were processed using the Wave Python Library [38]. Full quality checking of the processed data and post-processing to summary output variable was conducted using Stata v17 (StataCorp, College Station, TX, USA)[39]. A valid day of monitoring was defined as ≥16 hours of wear time within a 24-hour period, with ≥4 hours wear time in morning (00:00-06:00), noon (06:00-12:00), afternoon (12:00-18:00), and evening (18:00-00:00) quadrants. A minimum of four valid days of monitoring, including at least one weekend day, was required for inclusion in the analysis. Triaxial acceleration signals were converted to Euclidean Norm Minus One (ENMO), an omnidirectional measure of acceleration expressed in milli gravitational units (m*g*). ENMO values were reduced into five second epochs and averaged over monitoring days to provide an estimate of overall activity volume. ENMO thresholds of <45mg, 45-99mg and ≥100mg were applied to derive estimates of time spent sedentary, and in light (LPA) or moderate to vigorous intensity physical activity (MVPA) respectively [40, 41]. Total movement time encompassed all non-sedentary movement (≥45mg).

#### Cognitive battery

Data was downloaded from the NeurOn platform [42] as CSV files and quality checked for technical errors. Data were then processed using R (4.4.3 (2025-02-28 ucrt)[43]. For participants with repeated assessments due to technical issues, the final attempts where participants completed the battery were retained for analysis.

When inspecting the output files, missing data for some tests was noted due to technical error and were excluded from analyses.

For SRT, average reaction time (milliseconds; ms) was extracted and modelled using gamma distribution with log-link from the glmmTMB package (version 1.1.13) [44]. For WR, target accuracy (%) and target position accuracy (%) were both modelled for change between timepoints. Completion time in seconds was extracted from TMT-A and log-transformed during modelling; completion time (seconds) from TMT-B was modelled using gamma distribution with log-link. For DSB, the highest correct sequence was extracted. As this sequence was not continuous, a cumulative log-linked mixed model (CLMM) was chosen to model whether the probability of reaching a higher sequence increased between timepoints.

No modelling was attempted for the FL test as all participants achieved 100% target accuracy except for two participants at pre-intervention (achieving 80% accuracy).

#### Sleep diary

Data were exported from the Mantal platform as CSV files and cleaned by standardising times to 24-hour format and converting durations to minutes. Entries containing uninterpretable data or implausible calculated values (e.g. negative total sleep time) were manually reviewed. Errors were corrected where the intended values could be reliably determined; otherwise, the affected data were excluded from analysis.

Outcomes of interest included sleep onset latency (SOL), wakefulness after sleep onset (WASO), total sleep time (TST), sleep duration episode, and sleep efficiency (SE). Each of these were calculated from the CSV files imported into R. SOL is the time spent trying to fall asleep (minutes) and WASO the time spent awake during the night (minutes), both extracted directly from the diary.

TST was calculated by subtracting WASO from the period between when the participant reported falling asleep and the final awakening. Sleep duration episode is the time spent in bed, accounting for time spent in bed without attempting to sleep. It was calculated by summing total wake time and total sleep time.

An adapted SE was calculated by dividing the TST by the duration sleep episode and then multiplying by 100 to achieve a percentage score. This is different from typical SE which is calculated by TST divided by time spent in bed, multiplied by 100. This was thought to be less informative in this cohort as some participants may have spent the whole day in bed without the intention of sleeping. Where a participant had spent the day in bed, they were assigned “N/A” for the following questions:

“What time did you get into bed?”

“What time did you get out of bed?”

Participants were also asked to estimate how long they had slept in hours, and this was compared against the researcher calculated TST for agreement using a Bland–Altman plot. As each participant contributed multiple nights of data, each night was treated as a separate paired observation, allowing us to examine night-level agreement where both values existed.

For the purposes of plotting and calculating intraindividual variance, sleep diaries were filtered to only include those with seven complete days at either pre- and/or post-intervention, as this has been reported as the minimum number of days required to reach an acceptable (≥0.70) reliability in the form of intraclass correlation coefficient (ICC) [45]. However, all available data regardless of number of complete diary entries was used for statistical modelling and creation of summary tables.

Sleep satisfaction and sleep quality scores were also plotted by frequency of response from participants who were present at both timepoints and had seven diary entries. Sleep satisfaction assessed how rested an individual felt after they awoke on a scale of 1 to 5 (1: not at all well-rested to 5: very well-rested), and sleep quality on a scale of 1 to 5 (1: very poor to 5: very good).

TST, WASO and SOL were modelled for change overtime (WASO and SOL log(x + 1)-transformed). SE scores were divided by 100 to transform the percentage in a proportional score bounded between 0 and 1. An ordered beta regression model with logit link was then applied to assess the change between timepoints.

#### Statistical analysis

All data were processed, analysed and plotted using R (version 4.6).

For each exploratory outcome, sensitivity analyses were performed whereby the full dataset was modelled, with the model repeated on data filtered to include participants who had completed both timepoints. Unless specified otherwise, the results given are based on the full dataset model, and linear mixed models (LMMs) were used from the R package lmerTest (version 3.2.1)[46] and lme4 (version 1.1.36) [47] to test differences between pre- and post-intervention for secondary outcomes, fitting timepoint as a fixed effect and participant ID as a random effect, accounting for repeated measures. The effect size (b) is reported, and confidence intervals (CIs) were calculated where possible, with each model fit checked using check_model() from the performance package (version 0.17.1). For exploratory outcomes analysed with LMMs, Cohen’s d (d) was calculated as the model-estimated pre–post change (the fixed-effect estimate for timepoint, b) divided by the total standard deviation, √(σ²_participant + σ²_residual). For log-transformed outcomes, d is expressed on the log scale.

Intraindividual variation was assessed by calculating the coefficient variation (CV) for activity and sleep outcomes.

## Results

### Recruitment

Between April 2024 and February 2025, 38 individuals were screened for eligibility from which 29 were enrolled (Figure 2). Nine individuals were excluded due to recent medication changes (n=3), inability to adhere to the study timeline (n=2), another unrelated illness with fatigue as a core symptom (n=3), a current bacterial or fungal skin infection (n=2), or recent surgery requiring general anaesthesia (n=1). Some individuals met multiple exclusion criteria.

**Figure 2.**
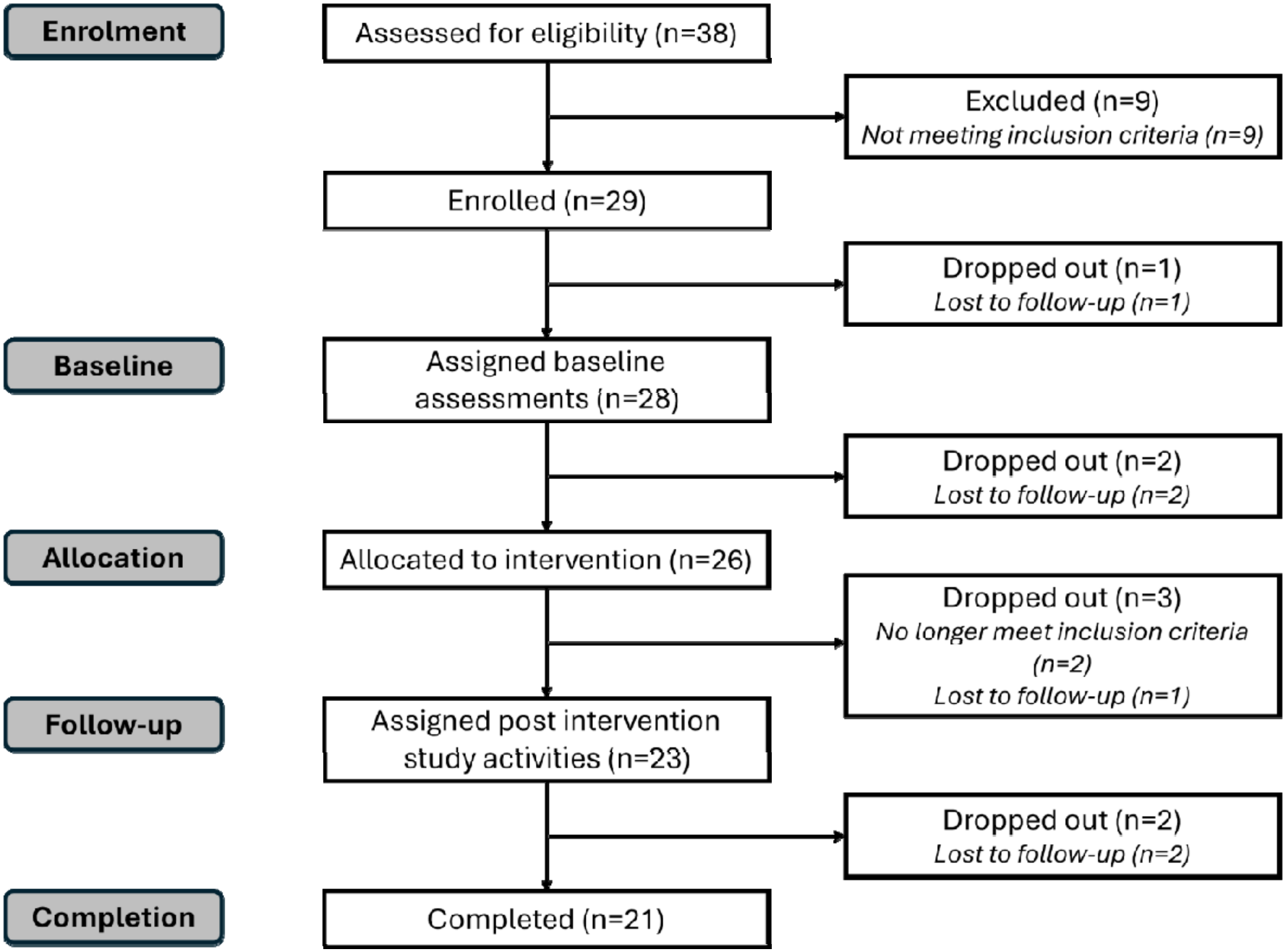
Light ME Up Consort Diagram

Of the 29 enrolled participants, 26 received the intervention, including two who inadvertently received dual-wavelength (670 and 740nm) lamps due to a manufacturer packaging error. Data from these two participants were included in feasibility analyses but excluded from exploratory outcome analyses.

Following intervention, three participants withdrew due to: medication changes (n=1), inability to adhere to the remaining study timeline (n=1), or deterioration in health (n=1). Twenty-two of 23 participants proceeding to post-intervention study activities completed all outcome measures and 21 completed the feedback questionnaire representing an overall completion rate of 72% (21/29). The two remaining participants were lost to follow-up or withdrew due to health deterioration (Figure 2).

### Demographics

Table 1 shows enrolled participants had a mean age of 49.7 years (SD 12.6), and the majority were female (n=23, 82%). The mean illness duration was 16.3 years (SD 9.6), with four (14%) reporting illness onset before the age of 18. Infection was the most frequently self-reported perceived illness trigger of ME/CFS onset (n=22, 79%), followed by stress (n=12, 43%). Based on baseline total FUNCAP scores, severity thresholds were inferred from the previous validation cohort thresholds [36]. Baseline total FUNCAP scores range from 0.5 to 5.7 with a mean of 3.2, suggesting recruitment of participants across the severity spectrum. Eight participants reported <2.5-points suggesting severe to very severe ME/CFS, whilst eight reported between 2.5 and 3.6-points suggesting moderate severity. A further seven reported 3.6 to 4.8-points, corresponding with mild to moderate severity (overlapping threshold in [36]), and three participants reported more than 4.8-points, suggesting better than mild severity.

**Table 1.** Light ME Up Participant Demographics and Clinical Characteristics.

|  | **n (%)** | **Mean ± SD** | **Range** |
|---|---|---|---|
| **Age (years)** |  | 49.7 (12.6) | 32-76 |
| **Length of illness (years)** |  | 16.3 (9.6) | 3-32 |
| **Sex** |  |  |  |
| Female | 23 (82) |  |  |
| Male | 5 (18) |  |  |
| **BMI** |  | 26.2 (6.0) | 18.2-40.7 |
| **Age of ME onset** |  | 33.4 (14.6) | 13-70 |
| <18 | 4 (14) |  |  |
| ≥18 | 24 (85) |  |  |
| **Self-reported ME/CFS Triggers<sup>1</sup>** |  |  |  |
| Infection | 22 (79) |  |  |
| Stress | 12 (43) |  |  |
| Surgery | 5 (18) |  |  |
| Toxin exposure | 1 (4) |  |  |
| Other | 3 (11) |  |  |
| FUNCAP total score | 26 | 3.2 ± 1.3 | 0.5-5.7 |

<sup>1</sup>Some participants reported more than one trigger

### Feasibility

Feedback questionnaires reporting acceptability of the study design, outcome measures and intervention are summarised in Table 2 with responses to individual questionnaire items detailed in supplementary tables S1-S3.

**Table 2.** Participant Reported Acceptability of Study Procedures.

|  | **Component** | **Ease / usefulness** | **Completed as intended** | **Happy with format** | **Burden / tolerability** |
|---|---|---|---|---|---|
| **Remote processes** | **Online consent** | Rated consent easy<sup>2</sup><br>17/21 (81%; 60–92) | — | Online preferred to paper<br>19/21 (90%; 71–97) | — |
|  | **Study website** | User friendly<br>19/21 (90%; 71–97) | No access issues<br>16/21 (76%; 55–89) | — | — |
|  | **Notifications** | Text prompts useful<br>19/21 (90%; 71–97) | — | Text preferable to email<br>21/21 (100%; 85–100) | Frequency about right<br>18/21 (86%; 65–95) |
| **Outcome measures** | **FUNCAP27** | Followed instructions<br>18/19<sup>1</sup> (95%; 75–99) | — | Online preferred to paper<br>17/19<sup>1</sup> (89%; 69–97) | Length acceptable<br>18/19<sup>1</sup> (95%; 75–99) |
|  | **Cognitive tests** | No difficulty understanding<br>15/21 (71%; 50–86) | — | Online preferred to paper<br>19/21 (90%; 71–97) | Completed without a flare<br>10/21 (48%; 28–68) |
|  | **Activity monitor** | — | Wore for 7 days<br>18/21 (86%; 65–95) | — | No alternative location wanted<br>18/21<sup>3</sup> (86%; 65–95) |
|  | **Sleep diary** | Instructions rated easy<sup>2</sup><br>16/21 (76%; 55–89) | Completed 7 days<br>18/21 (86%; 65–95) | Online preferred to paper<br>17/21 (81%; 60–92) | Both entries easy<br>11/21<sup>4</sup> (52%; 32–72) |
| **Intervention** | **Lamp** | Set up without help<br>18/21 (86%; 65–95) | No struggle with 9-11 am<br>9/21<sup>5</sup> (43%; 24–63) | — | Happy to use lamp again<br>21/21<sup>6</sup> (100%; 85–100) |

Each cell: item (favourable response), n/N (%; 95% Wilson CI). N = participants answering that item; — = not asked. Questionnaire respondents: 21.
<sup>1</sup>FUNCAP27 feedback was available from 19 participants; two respondents were excluded from these analyses because they could not recall what FUNCAP was.
<sup>2</sup>Ease items: 'somewhat easy' or 'very easy' on a five-point scale.
<sup>3</sup>Activity monitor location: no 'keep current location' option was offered; participants who answered section 4 but selected no alternative are counted as not wanting one.
<sup>4</sup>Sleep diary entries: recoded from a four-option item (both morning and evening entries easy).
<sup>5</sup>Lamp timing: 'sometimes' (n = 10) counted as not favourable.
<sup>6</sup>Lamp acceptability: 'Yes, with modifications' (n = 3) counted as favourable.

#### Intervention safety, acceptability and adherence

Two of the 26 participants reported adverse events: one experienced transient reddening of the skin on their chest, while the other reported tachycardia and reduced energy the day after the intervention. Both received the single wavelength, 670nm, lamp with no adverse events reported for dual wavelength lamps.

Eighteen of the 21 participants (86%) completing the feedback questionnaire were able to set up the lamp without assistance (Table 2). Nine (43%) reported no difficulties using the lamp within the prescribed 9:00-11:00 treatment window. Of the 12 participants reporting difficulties in using the lamp, 10 experienced these during some, but not all, sessions (supplementary Table S1). All participants were happy to use the lamp again (Table 2), although 14% requested modifications to the lamp protocol (supplementary Table S1).

Adherence to daily lamp use was high among the 26 participants using the lamp for a median of 14 days [IQR 13-14; range 12-14] throughout the 14-day intervention, with 18 of 26 (69.2%) completing all 14 sessions (Figure 3A). Overall, lamp use was reported for 354/363 (97.5%) sessions, of which 331 (93.5%) occurred within the prescribed treatment window. At the participant-level, the median number of days within the prescribed window was 14 [IQR 13-14; range 5-14], with 15 participants (58%) completing all 14 sessions within the window. The median time of lamp use was 10:02 [IQR 09:02 – 10:50; range 07:00 – 20:45] (Figure 3B).

**Figure 3.**
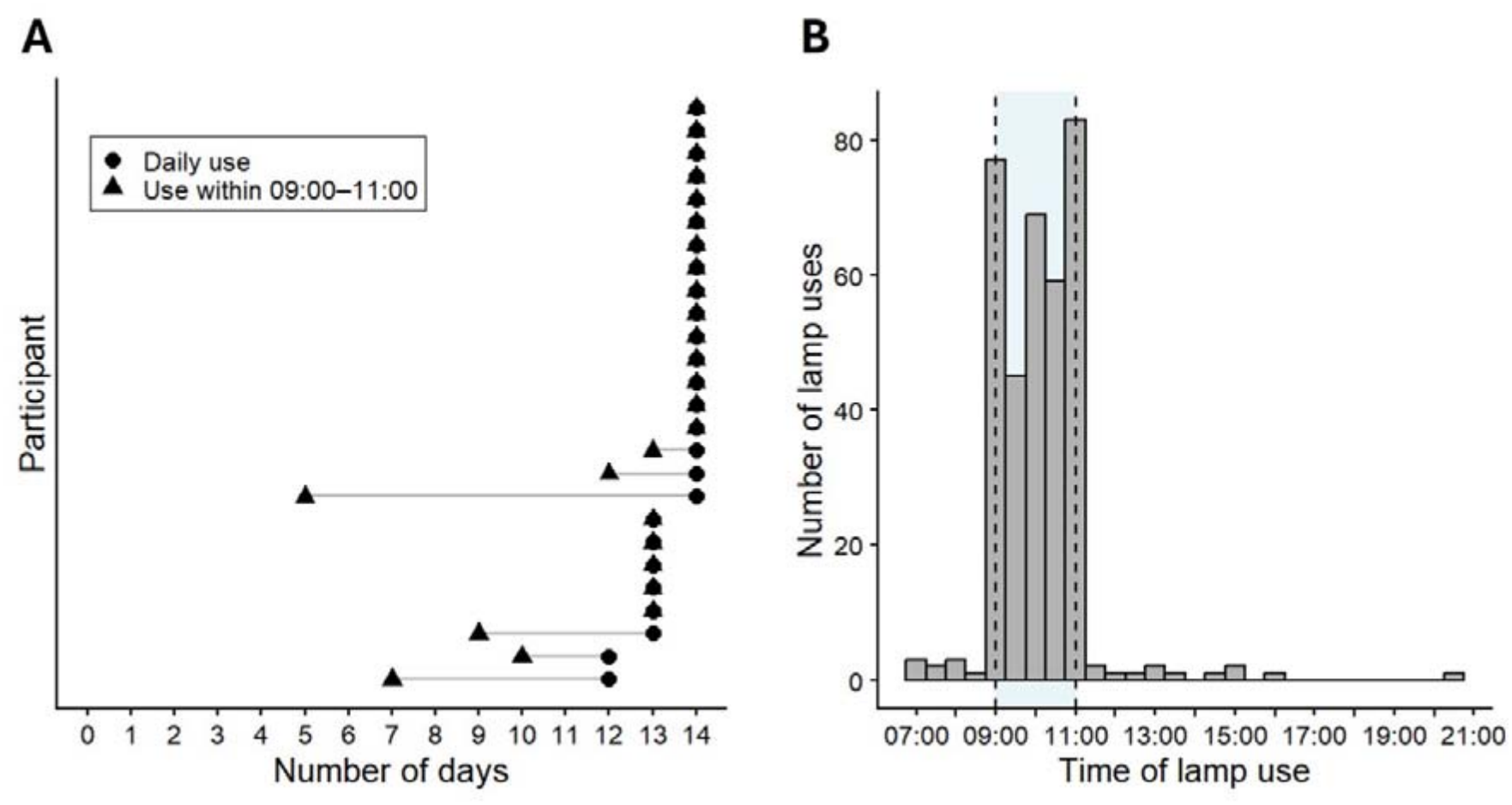
Adherence to the Photobiomodulation Therapy Protocol. (A) Number of days the lamp was used (circle) compared to the number of days participants used the lamp within the instructed 09:00-11:00 window (triangle). (B) Histogram of the time of lamp use by participants.

In open-text feedback, four participants perceived improvements in their health while two reported no improvements. Four participants requested a longer treatment window, with two reporting that they typically wake after 11:00. One participant reported needing ear defenders due to the noise of the internal fan.

#### Feasibility and acceptability of remote study procedures

Eighty one percent of the participants found the online consent procedure easy to complete, with 86% preferring to consent remotely without assistance from a member of the research team (Table 2; Table S1). Only two participants (10%) indicated a preference for paper-based consent.

The study website was considered user-friendly by 19/21 participants (90%) (Table 2), although six participants highlighted issues with date entry in open-text feedback.

Most participants found the SMS notifications useful for reminding them to complete study tasks (19/21, 90%) and considered their frequency appropriate (18/21, 86%) (Table 2; supplementary Table S1). However, open text feedback highlighted issues with notification timing, including overnight messages that disrupted sleep or meant the notification was missed.

#### Wrist-worn activity monitor safety, feasibility and acceptability

During the study, five mild adverse events were reported including skin irritation and eczema exacerbation. One participant reported difficult sleeping, but they were unsure whether this was caused by the activity monitor or the concurrent daily completion of the sleep diary.

Acceptability of the GENEActiv accelerometer was determined using participant feedback, while adherence was determined from accelerometer-derived wear time (pwear). Eighteen of 21 participants reported wearing the accelerometer continuously for seven days (Table 2). Seven participants reported discomfort while wearing the device, and three would have preferred to wear it on their upper arm (supplementary Table S3). Based on six complete 24-hour monitoring days (days 2-7), 13 of 27 participants (48%) at baseline and 11 of 22 (50%) at follow-up wore the activity monitor continuously without removal (Supplementary Figures S1 and S2). After filtering the data with quality thresholds (≥ 16-hour pwear across four days, including at least one weekend day), 24 of 27 (89%) participants had usable data for analysis at pre-intervention, followed by 20 of 22 (91%) participants at post-intervention.

#### Cognitive test feasibility and acceptability

Seventy one percent (15/21) of participants reported no difficulty understanding the cognitive test instructions, with 90% (19/21) preferring the online format used over paper-based testing (Table 2). However, 11/21 participants (52%) reported an exacerbation of symptoms during cognitive testing, with brain fog being the most frequently reported symptom (n=9) (supplementary Table S2). Despite this, of the 49 cognitive test batteries attempted across the two assessment timepoints, only one was terminated early by a participant (2%).

Self-reported fatigue worsened progressively throughout the cognitive test battery at both assessment timepoints, indicating increasing fatigue (Table 3). Among participants who completed fatigue rating at both timepoints (n=22), mean fatigue ratings worsened from 5.1±2.0 at the beginning of the battery to 3.6 ± 1.4 at end of the pre-intervention assessment. Similarly, at the post-intervention assessment, mean ratings decreased from 5.7 ± 2.3 to 4.5 ± 2.1. For those who completed all tests and provided a fatigue rating at the start and end of the battery, the average change in fatigue ratings (start to end; mean ± SD) were −1.32 ± 1.53 (n=19) at pre-intervention, and −1.18 ± 2.17 (n=22) at post-intervention.

**Table 3.** Fatigue ratings during cognitive testing at pre- and post-intervention.

|  | **Timepoint** |  |
| **Variable** | **Pre**<br>N = 22<sup>1</sup> | **Post**<br>N = 22<sup>1</sup> |
|---|---|---|
| **Beginning of tests** | 5.1 ± 2.0 | 5.7 ± 2.3 |
| **Post SRT** | 5.0 ± 1.9 | 5.3 ± 2.4 |
| **Post WR** | 4.9 ± 2.0 | 5.2 ± 2.2 |
| **Post TMT-A** | 4.5 ± 2.1 | 4.9 ± 2.2 |
| **Post TMT-B** | 3.8 ± 1.7 | 4.9 ± 2.1 |
| **Post DSB** | 3.5 ± 1.4 | 4.5 ± 2.3 |
| **End of tests** | 3.6 ± 1.4 | 4.5 ± 2.1 |

<sup>1</sup>Mean ± SD
Based on data filtered to individuals who completed measurements at both time points. Note that not all individuals have completed all cognitive tests in a battery.

#### Patient-reported outcome measure feasibility and acceptability

Ninety-five percent (18/19) of participants providing feedback on FUNCAP27 were satisfied with the questionnaire length and were able to follow the instructions (Table 2). Two (11%) would have preferred a paper-based version. Open-text feedback highlighted difficulties interpreting the response scales.

For the sleep diary instructions 76% (16/21) found them somewhat or very easy to follow, and 18 (86%) completed all seven days (Table 2). However, 10 (48%) reported difficulties completing either the morning and/or evening entries, with morning entries presenting the greatest challenge (n=9; supplementary Table S1). Four participants (19%) would have preferred a paper-based diary (Table 2). Open-text feedback highlighted the administrative burden of completing the diary and difficulties recording sleep patterns, particularly among participants with fragmented sleep and those who were bedbound.

#### Sleep reporting

Sleep diary compliance rates are summarised in supplementary Table S4. A diary was counted as attempted where at least one item was answered. Note that not every field may be answered by a participant where the field was not relevant, thus incomplete diaries were preferred over complete diaries as an indication of compliance. Of those completing the pre-intervention timepoint (n=27), 22 (81%) attempted all seven evening diary entries, and 26 (96%) attempted all seven morning diary entries. Median entries per participant were seven [IQR: 5-7] for evening diaries, and seven [IQR:6-7] for morning diaries. Of those who completed the post-intervention timepoint (n=22), 18 (82%) attempted all seven evening diary entries, and 20 (91%) attempted all seven morning diary entries. The median (IQR) for diaries per participant were seven [IQR:1-7] for both evening and morning entries.

The Bland-Altman plot assessing agreement between researcher calculated TST and participant estimated TST is shown in supplementary materials (Figure S8). Overall, a majority (93.8%) of points fell within the limits of agreement (dashed line; > −85.3 minutes; < 83.7 minutes), and a small number of sleep diaries (6.2%) fell outside of this range. A total of 42/317 diaries (13.2%) differed by an hour or more in their values and 184/317 (58%) differed by 15 minutes or less. Participant under estimating (negative value) of TST was most common (138/317; 43.5% diaries), followed by overestimating (128/317; 40.4%), whilst 51/317 (16.1%) diary entries agreed (value of zero).

### Exploratory analyses

The summary statistics of secondary outcomes are presented in supplementary material (Table S5).

#### FUNCAP27

The total FUNCAP27 scores were higher at post-intervention compared to pre-intervention (*b*=0.32 points, *p*=0.021, *d*= 0.26, 95% CI[0.063, 0.576]; Figure 4A). However, the change appeared bimodal, with most participants reporting very close to zero change, while four reported changes greater than one point, corresponding approximately to one severity level based on the literature [36] (Figure 4B).

**Figure 4.**
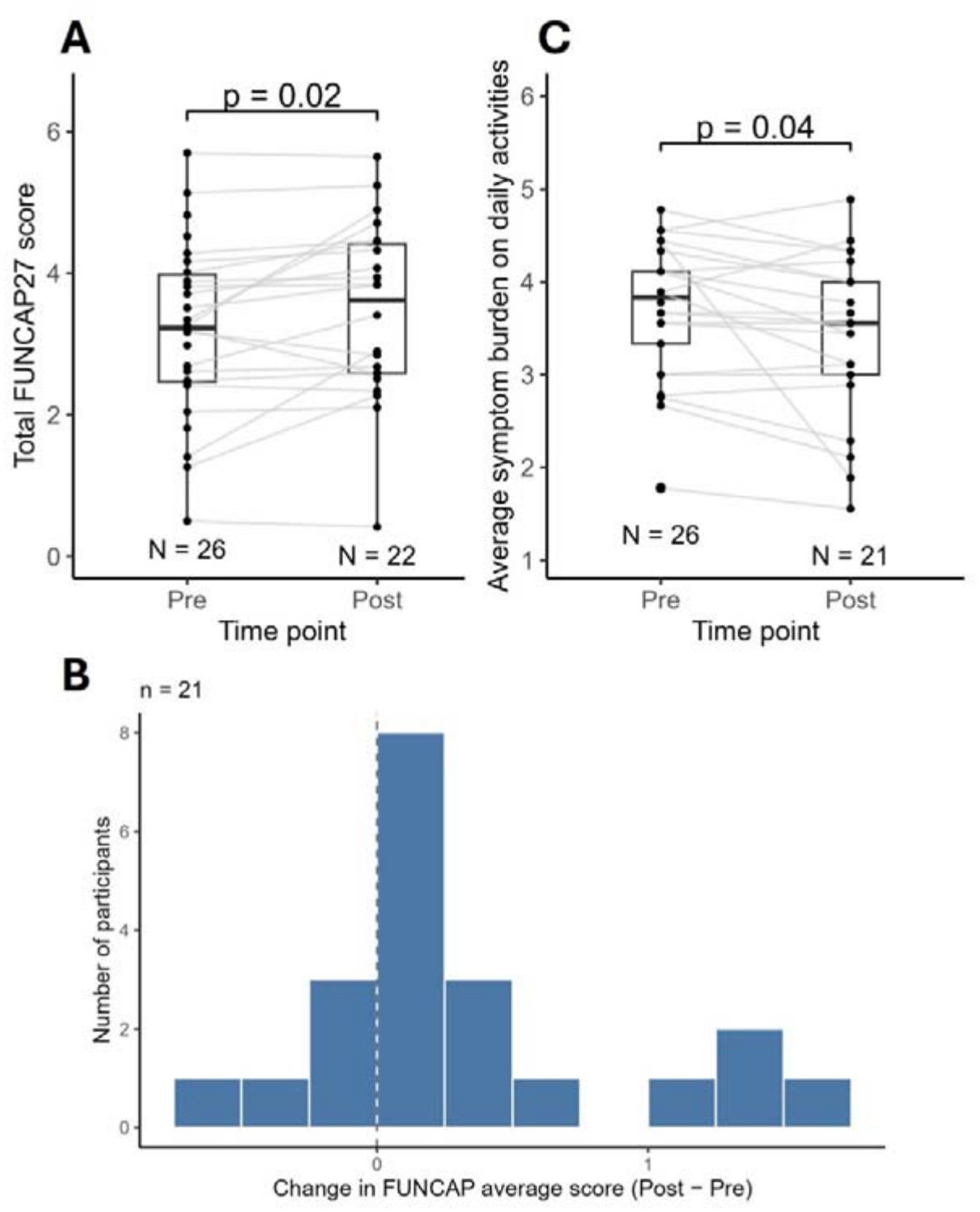
Comparison of functional capacity and symptom burden pre- and post-intervention. A) total score from the functional capacity questionnaire (FUNCAP27), calculated by averaging the average of each domain. A higher score indicates greater functional capacity. B) distribution of change scores, calculated by subtracting the total FUNCAP score at pre-intervention from FUNCAP score at post-intervention. C) Average symptom burden on daily activities, calculated across nine items. A higher score indicates a greater burden of symptoms on daily activities. Responses marked “not relevant” were excluded from the calculation. The significance value from linear mixed model testing is indicated between the boxplots. Each point represents a participant, and grey lines join the responses from the same participant.

Average symptom burden score was lower at post-intervention compared to pre-intervention (*b*=-0.29 points, *p*=0.037, *d*=-0.37, 95% CI[−0.549, −0.029]) suggesting overall symptoms became less restrictive in activities of daily living. One individual experienced a large (2.6-point) decrease from pre- to post-intervention whilst all others experienced a <1-point change (Figure 4C). When this observation was excluded from the model, there was a smaller effect size and confidence interval (*b*=-0.17 points, *p*=0.03, 95% CI[−0.325, −0.025]).

#### Activity monitoring

The outcomes are summarised in supplementary Table S5. Average ENMO was non-significantly higher at post-intervention compared to pre-intervention (*b*= 0.32 mg, *p*=0.708, *d*=0.04, 95% CI[−1.36, 2.04]; Figure 5A).

**Figure 5.**
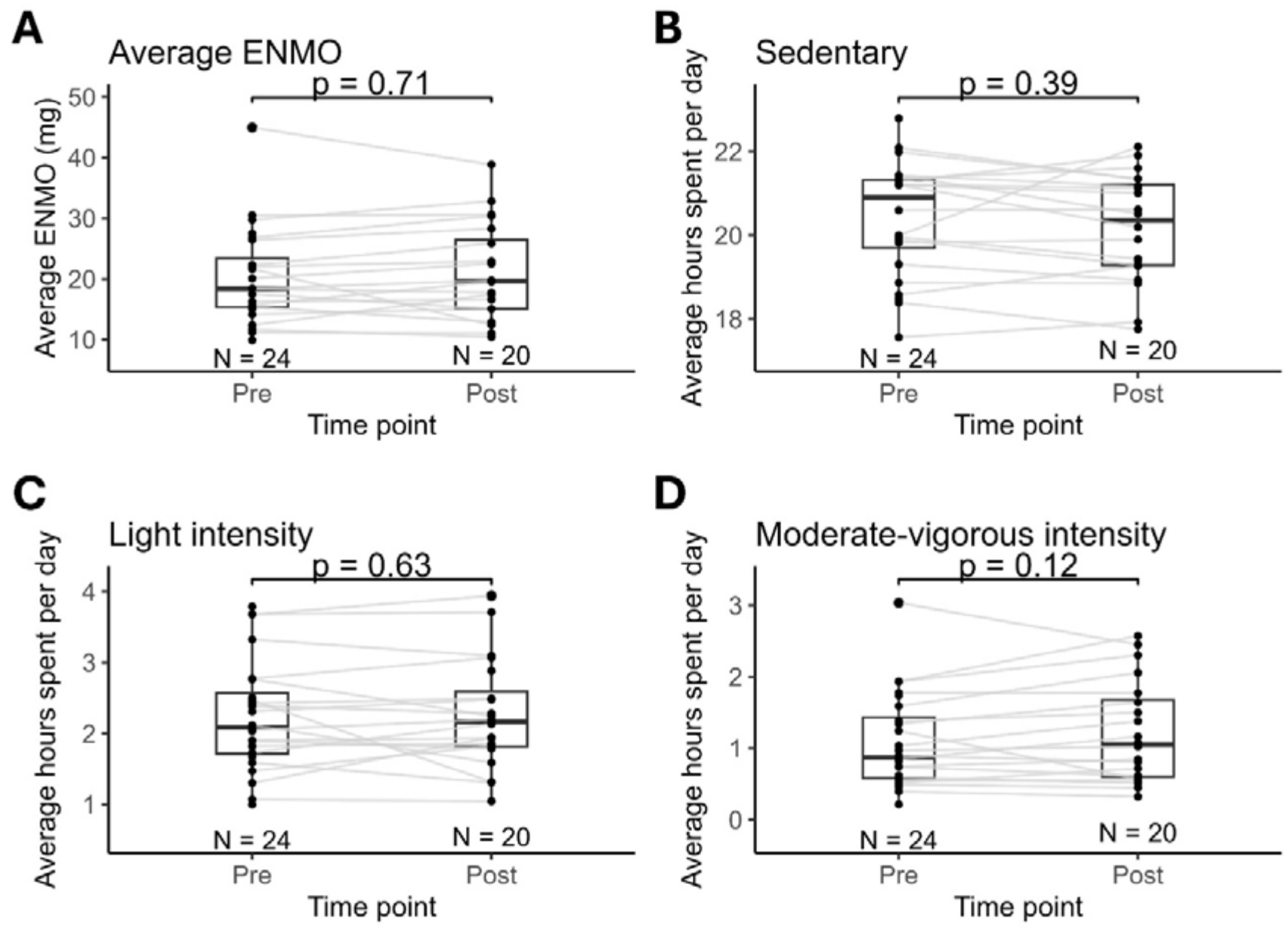
Comparison of objectively measured activity levels pre- and post-intervention. Boxplots of metrics extracted from the GENEActiv accelerometer, values have been averaged across complete days to give a single data point per participant, representative of an average day. Averages are based on four or more complete days including one weekend day. A day was classified as complete when the proportion of wear (pwear) was ≥16 hours within a 24-hour period, with ≥4 hours being spent in each quadrant: morning, noon, afternoon, and evening. The significance value from linear mixed model testing is indicated between the boxplots. Each point represents a participant, and grey lines join the responses from the same participant. A) Average daily acceleration (Euclidean Norm Minus One; ENMO) reported in milli-G (mg; milliunits of gravitational acceleration). B) Average daily time spent sedentary in hours (<45mg). C) Average daily time spent in light intensity movement in hours (45-99mg). D) Average daily time spent in moderate to vigorous intensity movement in hours (≥100mg).

Average hours spent within each activity category did not differ significantly. On average, less time was spent sedentary (*b*=-0.10 hours, *p*=0.386, *d*=-0.06, 95% CI[−0.332, 0.128]; Figure 5B) and in LPA (*b*=-0.03 hours, *p*=0.63, *d*=-0.03, 95% CI[−0.154, 0.093]; Figure 5C) in post-intervention compared to pre-intervention, but more time was spent in MVPA (*b*=0.068 hours, *p*=0.123, *d*=0.09, 95% CI[−0.018, 0.155]; Figure 5D). A breakdown of individuals daily movement patterns after quality filtering is shown in supplementary figure S4; S5; S6.

The CV of key activity outcomes was examined (supplementary Figure S3) with the category with the greatest average CV % was time spent in MVPA (pre: 21.7%, post: 24.6%), followed by total movement time (pre: 16.6%, post: 17%) and time spent in LPA (pre: 17.1%, post: 16.4%). Time spent sedentary was the most conserved (pre: 3.5%, post: 4.2%).

#### Cognitive measurements

Cognitive metrics are summarised in supplementary Table S5. On average, SRT was the only cognitive test which showed a statistically significant shift between timepoints; reaction time dropped from 424.2 ± 154.5 ms at pre-intervention to 349.5 ± 77.7 post-intervention (*b*=-0.15 (log-scale), *p*=0.028, 95% CI[−0.28, −0.02]; Figure 6A). Target accuracy within the WR test was comparable between timepoints (Table S5; Figure 6B; *b*= 0.28 percentage points, *p*=0.94, *d*=0.02, 95% CI: −7.32 to 8.44). Target position accuracy was, on average, not significantly higher at post-intervention (Table S5; Figure 6C; *b*= 6.07 percentage points, *p*=0.31, *d*=0.25, 95% CI: −5.23 to 18.20).

**Figure 6.**
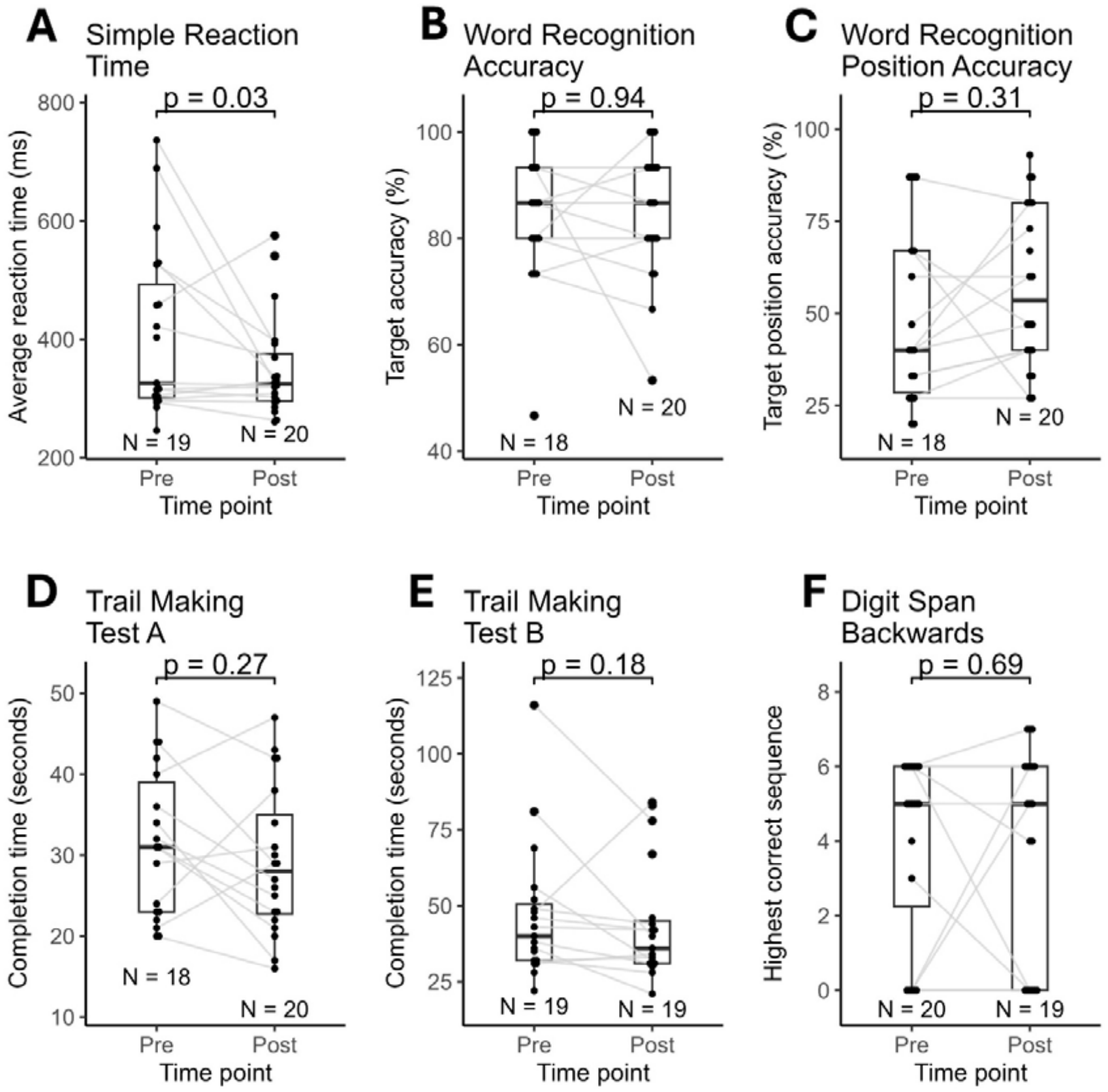
Boxplot of key cognitive outcomes from cognitive battery performed through NeurOn. The significance value from linear mixed model testing is indicated between the boxplots. Each point represents a participant, and grey lines join the responses from the same participant. The number of participants contributing to each time point is indicated at the base of each boxplot. A) Average reaction time (milliseconds) from simple reaction time test. B) Target accuracy (%) from word recognition test. C) Target position accuracy (%) from word recognition test. D) Completion time (seconds) from trail making test A. E) Completion time (seconds) from trail making test B. F) Highest correct sequence achieved in the digit span backwards test.

Both TMT-A and TMT-B showed shorter completion times at post- compared to pre-intervention on average (TMT-A: *b*= −0.09 (log-scale), p=0.27, *d*=-0.31, 95% CI[−0.26, 0.08]; TMT-B: *b*= −0.12 (log-scale), *p*=0.177, 95% CI[−0.29, 0.05]). TMT-A completion time decreased from 32.6 ± 8.8 seconds to 28.8 ± 9.6 seconds (Figure 6D), and TMT-B completion time from 50.7 ± 24.8 to 42.4 ± 19.2 seconds (Figure 6E).

The highest correct sequence from the DSB test was comparable and not significantly different (*b*= 0.27 (log-odds), *p*=0.69, 95% CI[−1.06, 1.61]) between timepoints (3.4 ± 2.9 vs 3.5 ± 2.9; Figure 6F). The FL test showed little variance, with participants achieving 98.1 ± 6.0 % target accuracy at pre-intervention and 100.0 ± 0.0 % target accuracy at post-intervention.

#### Sleep

Key sleep metrics are presented in supplementary Table S5. Average TST was not significantly higher at post- compared to pre-intervention (*b*= 4.867 minutes, *p*=0.642, *d*=0.05, 95% CI[−15.72, 25.31]; Figure 7A), nor was average sleep efficiency (*b* = 0.08 (log-odds), 95% CI [−0.10, 0.26], *p* = .409; Figure 7B). Plots of daily SE and TST for each participant are provided in supplementary Figure S9 and Figure S10.

**Figure 7.**
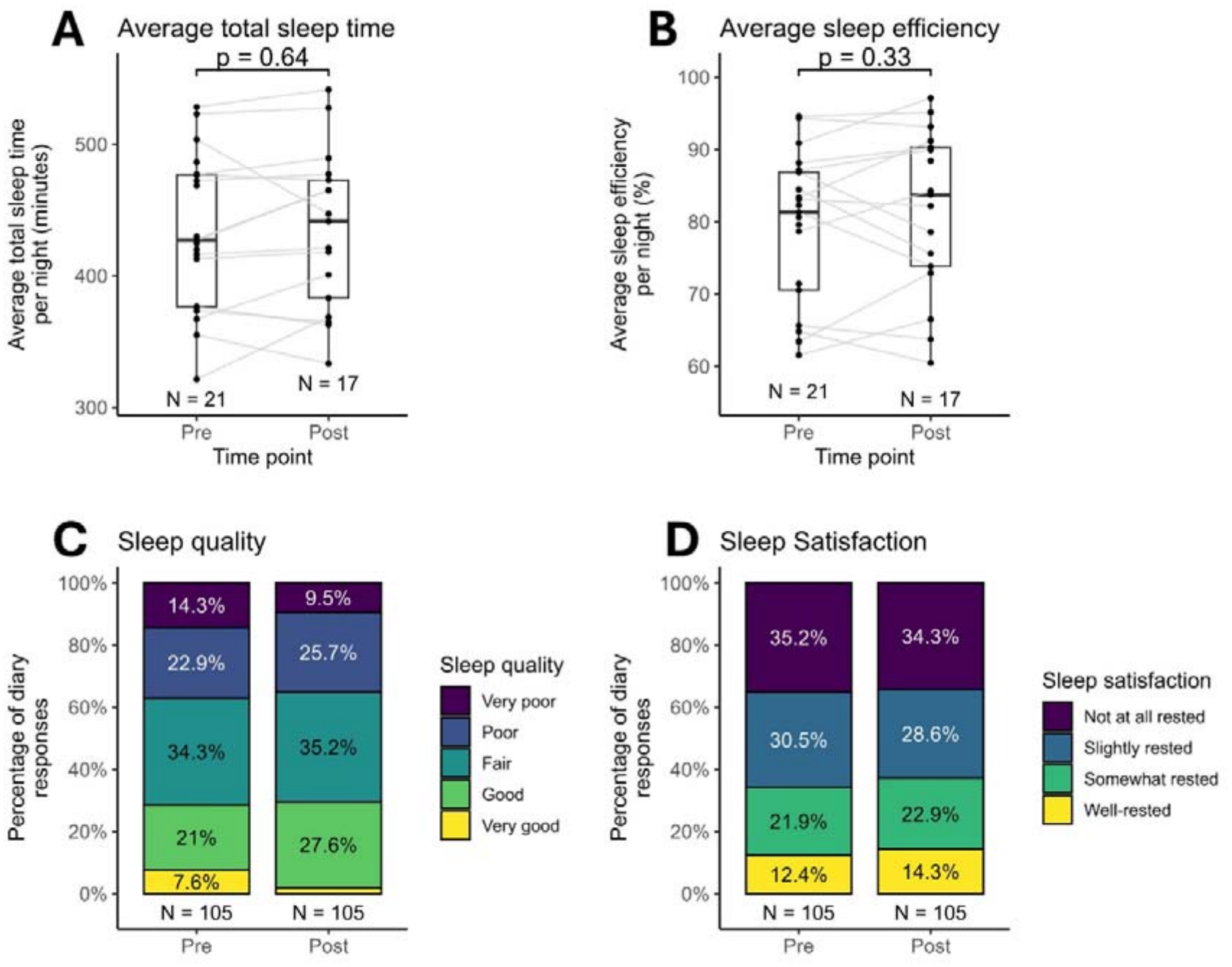
Summary of extracted sleep metrics from the consensus sleep diary at pre-intervention and post-intervention. For plots A and B: The significance value from linear mixed model testing is indicated between the boxplots. Each point represents a participant, and grey lines join the responses from the same participant. Data has been filtered to seven or more complete days and the average calculated to yield a single data point per participant, with the number of participants contributing to each time point stated under the boxplots. A) Average total sleep time (minutes) per night, calculated by subtracting wakefulness after sleep onset from the period between when the participant reported falling asleep and the final awakening. B) Average sleep efficiency (%) per night calculated by dividing the total sleep time by the total duration sleep episode and then multiplying by 100 to achieve a percentage score. C) Summary of response categories on quality of sleep. Percentages are based on data filtered to seven complete diary days per person, and participants present at both time points. D) Summary of response categories on satisfaction of sleep (how refreshed the participant felt). Percentages are based on data filtered to seven complete diary days per person, and participants present at both time points.

The intraindividual variation of sleep outcomes was estimated using CV (supplementary Figure S7) with the CV (%) representing day-to-day variability relative to each participant’s mean; higher values indicate greater variability with values >100% indicate within-participant SD exceeded the participant’s mean.

WASO exhibited the greatest CV at both pre-(100.3 ± 53.6%) and post-(104.6 ± 57.2%) timepoints, followed by SOL (pre: 86.6 ±59.5%, post: 91.8 ± 62.6%). TST was next highest (pre: 19.2 ± 12.5%, post: 14.7 ± 7.0%), then SE (pre: 16.5 ± 11.9%, post: 12.4 ± 7.8%), and lastly duration sleep episode (pre: 10.8 ± 7.5%, post: 8.8 ± 4.8%). Participants were also asked to subjectively rate their sleep quality and how rested they felt after sleep (Figure 7C and 7D, respectively). For clarity and comparability between timepoints, only participants with a complete set of sleep diaries at both timepoints were included. For sleep quality, most responses fell into ‘fair’ quality at both pre-(34.3%) and post-(35.2%) intervention. This was followed by ‘poor’ quality at pre-(22.9%), but ‘good’ quality at post-intervention (27.6%). At both timepoints, ‘Very good’ quality was the least common response (pre: 7.6%, post: 1.9%).

Approximately 16% (48/305) of total sleep diary entries suggested the participant was bed bound for that day and were assigned an ‘NA’ value for the time getting into bed or getting out of bed (occurring at either one or both timepoints). For this reason, sleep efficiency was calculated from time trying to sleep rather than time spent in bed.

Responses to the evening sleep diary, including details on caffeine, alcohol, and medication use, as well as number and length of daytime naps, are summarised in supplementary Table S6. Those who napped on at least one day of recording were 12/20 (60%) and 11/16 (69%) at pre- and post-intervention, respectively, with the median percentage of recorded days with naps 21% and 29%. Eight (40%) participants (pre-intervention) and five (31%) participants (post-intervention) reported drinking alcohol on at least one day of recording, but overall median consumption was zero drinks per day at both timepoints.

Thirteen (65%) and 11 (69%) participants reported caffeine consumption, with a median of 1.4 and 1.2 drinks per day at pre- and post-intervention. Overall, the median percentage of recorded days with caffeine consumption was 100% at both timepoints [IQR: 0-100%]. A total of 12 (60%) and 11 (69%) participants reported use of medication to help sleep on one day or more of recording at pre- and post-intervention respectively. At pre-intervention, the most reported medication type was “sedating antidepressant” (n=6; 30%), encompassing medications such as amitriptyline, nortriptyline, and mirtazapine, followed by analgesic medications (n=5; 25%) such as paracetamol, pregabalin, and ibuprofen. At post-intervention, analgesic use was most common (n=5; 31%), followed by sedating antidepressants (n=4). Note that medication types were not mutually exclusive and participants could report use of multiple medication types in a single evening.

## Discussion

This single-arm, open-label feasibility study assessed the acceptability, adherence and safety of daily, home-based PBM in people with ME/CFS, and to test the feasibility of a completely decentralised intervention trial in this difficult to access population. PBM was generally well accepted, adherence was good, and few mild adverse events occurred. The fully decentralised design, with remote, unsupervised consent and intervention delivery, online assessments and automated SMS reminders, were also well accepted. However, the acceptability of some outcome measures varied, and these need refinement before larger trials. Exploratory analyses, prompted by the proposed effects of PBM on mitochondrial function and altered mitochondrial bioenergetics in ME/CFS identified possible small improvements in functional capacity, symptom burden and processing speed. These changes cannot be attributed to PBM without a control group, but they support randomised, controlled trials of its efficacy.

### Acceptability, adherence and safety of PBM

Daily administration of PBM was widely accepted with good adherence to the protocol. However, more than half reported difficulties using the lamp within the 09:00-11:00. Previous research showed greater biological responses to 670nm red light when administered before midday, although significant increases were also observed as late as 13:00 [48, 49]. In addition, Guu et al. (2025) permitted self-administration of 850 nm near-infrared transcranial PBM at participants’ preferred time of day in a randomised, sham controlled trial in major depressive disorder, and reported significant improvements in sleep quality compared with sham [50]. A wider administration window may therefore improve acceptability and adherence in future ME/CFS studies, although the influence of administration time on therapeutic response requires further investigation.

PBM was generally well tolerated, with two of 26 participants reporting mild, self-resolving adverse events, consistent with the favourable safety profile reported in the PBM literature [21, 51]. Transient skin reddening, reported by one participant, is a recognised adverse effect of PBM [21, 52]. In contrast, tachycardia and extreme fatigue have not, to our knowledge, been reported previously. As both are recognised ME/CFS symptoms, these events may reflect fluctuations or deterioration of the underlying condition rather than a direct effect of PBM. Two participants also withdrew following the intervention because of deteriorating health, although any relationship to PBM is unclear. Abken et al. (2026) noted that research participation itself may trigger PEM, with symptom exacerbation lasting, days, weeks or longer [33]. Future ME/CFS trials should therefore monitor both intervention-related adverse events and the health consequences of study participation.

### Feasibility of the decentralised study design

To our knowledge, this is the first intervention to study a fully decentralised design in people with ME/CFS. Unsupervised consent, online assessments and automated SMS reminders, were well accepted. Most participants (86%) set up the lamp without assistance, and more than 70% reported that they could understand the instructions for study activities. A minority (10-20%) would have preferred paper formats for some assessments. Although decentralised study designs remove the need to attend in-person assessments, online procedures may still be difficult for people with severe or very severe ME/CFS. Future studies should offer flexible arrangements and allow participants to choose assessment formats that suit their circumstances. This would align with the NICE guidance recommending flexible, accessible care, and with the NIH ME/CFS Research Roadmap, which emphasises addressing barriers to research in participants across the spectrum of disease severity [1, 53].

### Feasibility of outcome measures

Complete rates were generally high, but several assessments imposed a burden that completion alone did not reveal.

To our knowledge, this is the first clinical trial to utilise FUNCAP as an outcome measure. FUNCAP is an ME/CFS-specific patient-reported outcome measure developed with patient involvement because of the lack of appropriate validated measures [36, 54]. We used the shorter 27-item version (FUNCAP27; the full version has 55 items). Nearly all participants found its length acceptable and its instructions easy to follow, supporting its use in future trials, its responsiveness to change and the threshold for a clinically meaningful improvement remain to be established.

Objective measures alongside patient-reported outcomes give a more comprehensive assessment of potential treatment effects in ME/CFS trials [55]. Self-reported adherence to seven days of accelerometer wear was high (86%), and usable data was obtained from 89% and 91% of participants at pre- and post-intervention respectively. As in previous studies, a few participants reported skin irritation, discomfort or rashes with the GENEActiv accelerometers, which have also been reported with other devices [56, 57] [58].

Postal delays left a small number of participants with insufficient data to meet the predefined quality threshold, despite additional recording time. Courier delivery could help; having participants activate the devices on receipt would avoid delay but risks accidental activation in transit or failure to start recording.

We also administered a battery of six cognitive tests, via NeurOn. Remote computerised cognitive test batteries have been used previously in ME/CFS, including the Cogstate Brief Screening Battery [59] and an automated telephone-based battery [60], but their acceptability and symptom-related burden have received less attention. Here, nearly all participants completed the battery without stopping early, yet approximately half reported symptom exacerbation during testing, and self-reported fatigue increased over the course of the battery. Technical problems also caused missed data or required repeat testing, adding further burden. These findings raise concerns about the suitability of this platform and battery for people with ME/CFS and highlight the need to balance the benefits of detecting exertion-related cognitive impairment against the risk of exacerbating symptoms.

The sleep diary (CSD-E) was similarly problematic. Although 86% of participants completed all seven days, approximately half reported difficulty with either morning or evening entries. Difficulties included sleep disruption and uncertainty about how to record periods spent in bed without sleeping, which was particularly relevant for bedbound participants and applied to 16% of diary entries. Participant-estimated TST agreed exactly with only 16% of diary entries, although 58% differed by no more than 15 minutes. A previous study in ME/CFS using only the morning component reported higher completion (95.7%), over a shorter, six-day diary [61]. Because participants found morning entries harder than evening entries, removing the evening component may not improve acceptability. Wearable activity monitors may offer an alternative or complementary measure of sleep, although their suitability requires evaluation.

Collectively, these findings show that participant burden must be considered alongside completion rates and data quality; high completion does not necessarily mean an assessment is acceptable or appropriate for people with ME/CFS. Future trials should weigh symptom exacerbation as well as data completeness when selecting outcome measures.

### Interpretation of exploratory findings

Exploratory analyses identified improvements in functional capacity, symptom burden and SRT after PBM. One proposed mechanism is absorption of red light by CCO, which may influence mitochondrial respiration, ATP production and redox signalling, with downstream effects on cellular and inflammatory pathways [62]. Modulation of mitochondrial bioenergetics could therefore explain the improvement in FUNCAP27, which captures both physical and cognitive functional capacity, but this is speculative because mitochondrial function was not assessed.

FUNCAP27 scores increased by ≥1 point in four (∼20%) of participants, equivalent to a one-level difference in severity classification [36]. Previous research has shown high test-retest reliability of FUNCAP over two weeks, but this does not establish that the changes observed here exceed normal within-person variability [63], so natural fluctuations and other non-intervention effects cannot be excluded. Not all participants improved, and future studies should establish criteria for clinically meaningful improvements to determine the proportion who benefit.

SRT was the only one of six cognitive tests to show a small improvement. Exertion may worsen cognitive impairment in ME/CFS, particularly in attention, processing speed and working memory [64–68], and processing speed has been proposed as a more sensitive measure of objective cognitive deficits in ME/CFS [59], which may explain why only SRT differed between timepoints. However, SRT assesses a limited aspect of cognition and is susceptible to practise effects [69]. The improvement should therefore be interpreted cautiously, given the absence of a control group and the number of cognitive outcomes assessed.

No changes were observed in sleep parameters or physical activity. Alongside limited statistical power, timing may have contributed: sleep diaries and accelerometery were completed after the functional capacity and cognitive assessments, lengthening the interval since the intervention. Shinhmar et al. (2021) found improvements in colour contrast sensitivity in the eye after a single 670nm light exposure in healthy middle-aged and older adults was greater at three hours than at one-week, although it remained significant relative to baseline at both time points [48]. This suggests that some PBM-associated improvements may diminish over time, although their relevance to clinical outcomes in ME/CFS is uncertain. Assessments during treatment and at multiple post-intervention timepoints could help characterise the onset, magnitude and duration of any potential therapeutic effects.

Overall, these exploratory findings should be interpreted with caution given the small sample, absence of a control group, natural symptom fluctuations and repeated testing.

### Study limitations

ME/CFS diagnoses were self-reported and were not confirmed by clinical records, introducing the possibility of misclassification, and we could not establish which diagnostic criteria participants met. Different case definitions can identify groups with different symptom profiles and functional impairment [70–72], with some evidence of biological differences [73]. This limits comparability with other ME/CFS cohorts and highlights the importance of applying clearly defined diagnostic criteria in future trials.

In addition, the study-specific feedback questionnaire was administered at the end of the study, requiring participants to evaluate procedures completed several weeks earlier. Given the cognitive difficulties frequently reported in ME/CFS, recall may have been affected: two participants, for example, could not remember what the FUNCAP27 questionnaire was whilst completing the feedback questionnaire. Collecting feedback immediately after each procedure may reduce this problem in future feasibility studies.

### Implications for future research

Participants were recruited on a first-come, first-served basis. Future studies should consider stratified recruitment to represent the full spectrum of ME/CFS severity, which may require adaptations such as flexible assessment schedules and lower-burden outcome measures for people with more severe illness.

Sample size calculations must allow for likely variation in scores between and within individuals. Based on the observed change in FUNCAP27 after two weeks of PBM (b=0.32; 95% CI=0.063 to 0.576; n=22), and the observed loss to follow-up of 21% (6/28), preliminary calculations suggest that a parallel-group trial would need approximately 83 participants per group, assuming no change in the control group. Placebo responses, regression to the mean and differences in outcome variability could substantially increase this. Alternatively, detecting a difference in responder proportions of 20% in the intervention group and 5% in the control group would require approximately 100 participants per group for 90% power. These estimates should be refined once a threshold for clinically meaningful improvement is established.

Future trials should incorporate an appropriate placebo control. Previous PBM trials have used identical devices with reduced light output, red-painted LED bulbs, or devices emitting no therapeutic light with physically blinded participants [74–77]. However, reduced-output devices may retain biological activity, and physical blinding requires supervision that is incompatible with fully decentralised trials. Identifying a placebo that maintains blinding is therefore an important consideration.

Finally, trials should incorporate biological measures to investigate whether PBM influences mitochondrial function in ME/CFS. Assessments of mitochondrial respiration, ATP production and oxidative stress show whether PBM changes cellular bioenergetics and whether such changes are associated with clinical outcomes. Given the proposed involvement of mitochondrial redox signalling in inflammatory regulation, inflammatory markers may also help detect downstream effects. Together with clinical outcomes, biological measures could help identify participant subgroups with different treatment responses.

## Conclusion

Daily, home-based PBM was generally well tolerated by people with ME/CFS, with few mild adverse events. The fully decentralised design was feasible for remote interventional research and may potentially facilitate participation among individuals who cannot attend in-person studies. However, future studies should reduce participant burden and minimise data loss. The exploratory findings support further investigation of PBM in larger, adequately powered, randomised, placebo-controlled trials, although no conclusions regarding efficacy can be drawn from the present study.

## List of abbreviations

PBM: Photobiomodulation
ME: Myalgic encephalomyelitis
CFS: Chronic fatigue syndrome
PEM: Post-exertional malaise
LLLT: Low-level light therapy
FDA: Food and Drug Administration
CCO: Cytochrome C oxidase
ATP: Adenosine triphosphate
LED: Light-emitting diode
SRT: Simple reaction time
WR: Word recognition
TMT-A: Trail making test A
TMT-B: Trail making test B
DSB: Digit span backwards
FL: Fragmented letters
CSD-E: Consensus sleep diary version E
ENMO: Euclidean Norm Minus One
mg: Mult gravitational units
LPA: Light physical activity
MVPA: Moderate-vigorous physical activity
ms: Milliseconds
CLMM: Cumulative log-linked mixed model
SOL: Sleep onset latency
WASO: Wakefulness after sleep onset
TST: Total sleep time
SE: Sleep efficiency
LMM: Linear mixed models
CIs: Confidence intervals
CV: Coefficient variation
IQR: Interquartile range

## Additional files

The supplementary figures and tables document contains six supplementary tables and 10 supplementary figures, referred to throughout this manuscript.

## Declarations

### Ethics approval and consent to participate

This study was granted favourable ethical approval by the Faculty of Medicine and Health Sciences Research Ethics Subcommittee (application number: ETH2223-2090), registered on ClinicalTrials.gov (TRN: NCT06145867; 16 November 2023), and conducted in accordance with the principles of the Declaration of Helsinki. All study participants provided informed consent to take part in this research.

### Consent for publication

Not applicable.

### Availability of data and materials

The datasets analysed during the current study are available from the corresponding author on reasonable request.

## Author’ contributions

KAS and SRC conceptualised the study. KAS, SRC, AnH, SP, GS and KS contributed to study design and methodology. KAS conducted the study and collected the data. KAS, AJA, RY and AlH contributed to data analysis, with RY performing the statistical analyses and GS providing statistical advice. KAS and RY prepared the original manuscript draft. All authors reviewed and edited the manuscript and approved the final version.

## Acknowledgements

We thank Dr Beata Dela-Jaworska for acting as the study medical advisor, Professor Glen Jeffery for providing guidance on the intervention, Professor Michael Hornberger and Dr Gudrun Lange for their guidance on cognitive tests, the charity Invest in ME Research UK for advertising the study, the QIB ME/CFS PPI panel for assisting with the refinement of participant-facing documents, and to all the participants who took part in the Light ME Up study.

During data analysis, ChatGPT and Claude were used to assist with R script coding and debugging. During the preparation of this manuscript, ChatGPT and Claude were used to improve grammar and language clarity. KS and RY reviewed and edited the content as needed and take full responsibility for the content of this publication.

