## Supplementary figures and tables for "Light ME Up: A single-arm open-label feasibility study assessing photobiomodulation (PBM) therapy for Myalgic Encephalomyelitis (ME)"

Supplementary Table 1. Responses summary from feedback questionnaire.

| code | question | response | n (%) | N |
| --- | --- | --- | --- | --- |
| S1Q1 | How easy did you find the online consenting procedure | Hard | 0 (0%) | 21 |
|  |  | Somewhat hard | 0 (0%) | 21 |
|  |  | Neither | 4 (19%) | 21 |
|  |  | Somewhat easy | 5 (24%) | 21 |
|  |  | Very easy | 12 (57%) | 21 |
| S1Q2 | Would you have found it easier to complete a paper version of the consent form | Yes | 2 (10%) | 21 |
|  |  | No | 19 (90%) | 21 |
| S1Q3 | Which of the following consenting procedures would you find the easiest | Remote, unsupervised (as used) | 18 (86%) | 21 |
|  |  | In person | 0 (0%) | 21 |
|  |  | Phone | 1 (5%) | 21 |
|  |  | Video call | 2 (10%) | 21 |
| S2Q1 | Were you happy with the length of the FUNCAP functional capacity questionnaire | Yes | 18 (95%) | 19 |
|  |  | No | 1 (5%) | 19 |
| S2Q3 | Were you able to follow the instructions to complete FUNCAP | Yes | 18 (95%) | 19 |
|  |  | No | 1 (5%) | 19 |
| S2Q5 | Would you have preferred to complete a paper version of FUNCAP | Yes | 2 (11%) | 19 |
|  |  | No | 17 (89%) | 19 |
| S3Q1 | Were you able to complete all of the online cognitive function assessments without experiencing symptom flares | Yes | 10 (48%) | 21 |
|  |  | No | 11 (52%) | 21 |
| S3Q4 | Did you have any difficulty understanding how to complete any of the online cognitive function assessments | Yes | 6 (29%) | 21 |
|  |  | No | 15 (71%) | 21 |
| S3Q6 | Would you have preferred to complete paper versions | Yes | 2 (10%) | 21 |
|  |  | No | 19 (90%) | 21 |
| S4Q1 | Were you able to wear the activity monitor continuously for 7 days | Yes | 18 (86%) | 21 |
|  |  | No | 3 (14%) | 21 |
| S5Q1 | How easy did you find the sleep diary instructions to follow | Hard | 1 (5%) | 21 |
|  |  | Somewhat hard | 2 (10%) | 21 |
|  |  | Neither | 2 (10%) | 21 |
|  |  | Somewhat easy | 10 (48%) | 21 |
|  |  | Very easy | 6 (29%) | 21 |
| S5Q3 | Were you able to complete the sleep diary for the full seven days | Yes | 18 (86%) | 21 |
|  |  | No | 3 (14%) | 21 |
| S5Q5 | Which sleep diary entries did you find easier to complete | Both easy | 11 (52%) | 21 |
|  |  | Morning easy only | 1 (5%) | 21 |
|  |  | Evening easy only | 7 (33%) | 21 |
|  |  | Both hard | 2 (10%) | 21 |
| S5Q6 | Would you have preferred a paper copy of the sleep diary to complete | Yes | 4 (19%) | 21 |
|  |  | No | 17 (81%) | 21 |
| S6Q1 | Did you require assistance to set up and use the lamp | Yes | 3 (14%) | 21 |
|  |  | No | 18 (86%) | 21 |
| S6Q3 | For the lamp to be effective exposure to the light has to be between 9 am and 11 am Did you struggle to use the lamp at this time | Yes | 2 (10%) | 21 |
|  |  | Sometimes | 10 (48%) | 21 |
|  |  | No | 9 (43%) | 21 |
| S6Q4 | Did you experience any side effects from using the lamp | Yes | 1 (5%) | 21 |
|  |  | No | 20 (95%) | 21 |
| S6Q6 | Would you be happy to use the lamp again | Yes | 18 (86%) | 21 |
|  |  | Yes, with modifications | 3 (14%) | 21 |
|  |  | No | 0 (0%) | 21 |
| S7Q1 | Did you have any issues with accessing the study website E g would it not load in your internet browser | Yes | 5 (24%) | 21 |
|  |  | No | 16 (76%) | 21 |
| S7Q3 | Did you find the study website user friendly | Yes | 19 (90%) | 21 |
|  |  | No | 2 (10%) | 21 |
| S8Q1 | Did you find the study prompts by text notification useful to remind you to undertake study tasks | Yes | 19 (90%) | 21 |
|  |  | No | 2 (10%) | 21 |
| S8Q2 | Did you find the frequency of study notifications useful | About right | 18 (86%) | 21 |
|  |  | Too frequent | 1 (5%) | 21 |
|  |  | Not frequent enough | 2 (10%) | 21 |
| S8Q3 | Would it have been more useful to receive email prompts rather than text prompts | Yes | 0 (0%) | 21 |
|  |  | No | 16 (76%) | 21 |
|  |  | Either is fine | 5 (24%) | 21 |
| S4Q3_none | Activity monitor: chose an alternative body location? (derived from S4Q3) | Alternative chosen | 3 (14%) | 21 |
|  |  | None chosen | 18 (86%) | 21 |
| diary_morning_easy | Sleep diary: morning entry easy (derived from S5Q5) | No | 9 (43%) | 21 |
|  |  | Yes | 12 (57%) | 21 |
| diary_evening_easy | Sleep diary: evening entry easy (derived from S5Q5) | No | 3 (14%) | 21 |
|  |  | Yes | 18 (86%) | 21 |

Supplementary Table 2. Self-reported symptom flares during or after the cognitive assessments, as reported through the feedback questionnaire.

| Symptom | n/N (%) |
| --- | --- |
| Brain fog | 9/21 (43%) |
| Other | 5/21 (24%) |
| Flu-like symptoms | 1/21 (5%) |
| Headaches | 1/21 (5%) |
| Joint pain | 1/21 (5%) |
| Muscle pain | 1/21 (5%) |
| Sleep difficulties | 1/21 (5%) |
| Sensitivity to light or sound | 0/21 (0%) |
| Sore throat | 0/21 (0%) |
| More than one symptom could be selected. | |

Supplementary Table 3. Preferred alternative activity monitor locations as indicated on the feedback questionnaire.

| Body location | n/N (%) |
| --- | --- |
| Upper arm | 3/21 (14%) |
| Ankle | 0/21 (0%) |
| Back | 0/21 (0%) |
| Chest | 0/21 (0%) |
| Head | 0/21 (0%) |
| Hip | 0/21 (0%) |
| Thigh | 0/21 (0%) |
| More than one location could be selected. Default location was the wrist. | |

Supplementary Table S4. Sleep diary compliance for morning and sleep diary entries. A diary entry was counted as attempted where at least one item had been answered.

|  |  | **Pre** | **Post** |
| --- | --- | --- | --- |
| **Evening** | Participants, n | 27 | 22 |
|  | Diaries attempted, n of expected (%) | 182 of 189 (96) | 143 of 154 (93) |
|  | Diaries per participant, median (range) | 7 (5–7) | 7 (1–7) |
|  | Attempted all 7 diaries, n (%) | 22 (81) | 18 (82) |
| **Morning** | Participants, n | 27 | 22 |
|  | Diaries attempted, n of expected (%) | 188 of 189 (99) | 145 of 154 (94) |
|  | Diaries per participant, median (range) | 7 (6–7) | 7 (1–7) |
|  | Attempted all 7 diaries, n (%) | 26 (96) | 20 (91) |
| A diary was counted as attempted if at least one item was answered. Expected diaries = participants × 7 days. Participants are those with any diary entry at that timepoint. | | | |

Supplementary Table 5. Exploratory outcomes at pre- and post-intervention. Representative of all available data. Sensitivity analyses also noted between linear mixed models ran on all data (unfiltered column) and balanced data whereby participants were filtered to those who completed both timepoints (filtered column).

|  | **Variable** | **Time point** | | **UNFILTERED** | **FILTERED** |
| --- | --- | --- | --- | --- | --- |
|  |  | **Pre-** | **Post-** | **ꞵ(95% CI), p value, cohens D (d)** | |
| **FUNCAP** | **Total FUNCAP27 Score** | 3.2 ± 1.3 | 3.5 ± 1.3 | ꞵ=0.32(0.063; 0.576),  p=0.021, d=0.26 | ꞵ=0.33(0.07; 0.59),  p=0.019 |
|  | **Average symptom burden score** | 3.70 ± 0.7 | 3.41 ± 0.9 | ꞵ=-0.29(-0.549; -0.029),  p=0.037, d=-0.37 | ꞵ=-0.29(-0.556; -0.018),  p=0.045 |
| **COGNITIVE TESTS** | **SRT reaction time (milliseconds)** | 424.2 ± 154.5 | 349.5 ± 77.7 | ꞵlog-link=-0.15(-0.28; -0.02),  p=0.028 | ꞵlog-link=-0.17(-0.32; -0.02),  p=0.027 |
|  | **WR target accuracy (%)** | 83.9 ± 7.2 | 81.1 ± 12.7 | β= 0.276 (-7.32; 8.44)  p=0.944, d=0.02 | β= -2.78 (-10.93; 5.38)  p=0.508 |
|  | **WR target position accuracy (%)** | 47.3 ± 18.8 | 51.8 ± 18.8 | β= 6.07 (-5.23; 18.20)  p=0.308, d=0.25 | β= 4.42 (-7.88; 16.71)  p=0.480 |
|  | **TMT-A completion time (seconds)** | 32.6 ± 8.8 | 28.8 ± 9.6 | ꞵlog= -0.09 (-0.26; 0.08)  p=0.273, d=-0.31 | ꞵlog= -0.14 (-0.34; 0.05)  p=0.168 |
|  | **TMT-B completion time (seconds)** | 50.7 ± 24.8 | 42.4 ± 19.2 | ꞵlog-link= -0.120 (-0.29; 0.05)  p=0.177 | ꞵlog-link= -0.174 (-0.36; 0.01)  p=0.065 |
|  | **DSB highest correct sequence** | 3.4 ± 2.9 | 3.5 ± 2.9 | Βlog-odds= 0.27 (-1.06; 1.61)  p=0.690 | Βlog-odds= 0.09 (-1.57; 1.76)  p=0.912 |
|  | **FL target accuracy (%)** | 98.1 ± 6.0 | 100.0 ± 0.0 | NA |  |
| **MORNING SLEEP DIARY** | **Sleep efficiency (%)** | 79.5 ± 16.7 | 82.1 ± 14.4 | Βlog-odds= 0.08 (-0.10; 0.26)  P=0.409 | Βlog-odds= 0.06 (-0.12; 0.24)  P=0.509 |
|  | **Total sleep time (minutes)** | 433.5 ± 106.5 | 434.2 ± 85.7 | β= 4.867 (-15.72; 25.31)  p=0.642, d=0.05 | β= 7.10 (-11.95; 26.17)  p=0.465 |
|  | **WASO (minutes)** | 37.9 ± 49.4 | 43.0 ± 56.6 | ꞵlog= -0.08 (-0.39; 0.25)  p=0.646, d=-0.04 | ꞵlog= -0.128 (-0.46; 0.20)  p=0.444 |
|  | **SOL (minutes)** | 53.7 ± 76.4 | 38.3 ± 49.2 | ꞵlog= 0.085 (-0.14; 0.31)  p=0.448, d=0.06 | ꞵlog= 0.115 (-0.10; 0.33)  p=0.289 |
|  | **Sleep duration episode (minutes)** | 550.0 ± 93.2 | 538.8 ± 113.6 | β= 2.633 (-15.38; 20.44)  p=0.773, d=0.03 | β= 4.899 (-13.16; 22.97)  p=0.595 |
| **ACTIVITY MONITOR** | **Average ENMO** | 19 (15, 25) | 20 (15, 27) | ꞵ= 0.321 (-1.36; 2.04),  p=0.708, d=0.04 | ꞵ= 0.24 (-1.47; 1.95),  p=0.784 |
|  | **Movement time, hours/day (≥45 milli-g)** | 3.4 ± 1.4 | 3.5 ± 1.5 | ꞵ=0.038 (-0.148; 0.224),  p=0.691, d=0.02 | ꞵ=0.03 (-0.15; 0.21),  p=0.714 |
|  | **Time in sedentary (hours)** | 20.4 ± 1.5 | 20.1 ± 1.6 | ꞵ=-0.102 (-0.332; 0.128),  p=0.386, d=-0.06 | ꞵ=-0.095 (-0.327; 0.137), p=0.423 |
|  | **Time in light intensity (hours)** | 2.3 ± 0.9 | 2.3 ± 0.9 | ꞵ=-0.030 (-0.154; 0.093),  p=0.63, d=-0.03 | ꞵ=-0.031 (-0.147; 0.085), p=0.596 |
|  | **Time in moderate-vigorous intensity (hours)** | 1.1 ± 0.7 | 1.3 ± 0.8 | ꞵ=0.068 (-0.018; 0.155),  p=0.123, d=0.09 | ꞵ=0.065 (-0.024; 0.153), p=0.151 |
|  | *^1^* Mean ± SD, Median (Q1, Q3) | | |  |  |

Supplementary Table 6. Responses from the evening sleep diary at pre- and post- timepoint. Participants who had completed 7 days of more were included and those with dual wavelength lamps were removed.

|  | **Pre (N = 20)** | **Post (N = 16)** |
| --- | --- | --- |
| **Naps and dozing** |  |  |
| Napped or dozed on ≥1 day, n (%) | 12 (60) | 11 (69) |
| Days with a nap or doze, % | 21 [0–50] | 29 [0–61] |
| Naps per day | 0.2 [0.0–0.8] | 0.3 [0.0–0.6] |
| Nap time per day, min | 13 [0–19] | 8 [0–35] |
| **Alcohol** |  |  |
| Drank alcohol on ≥1 day, n (%) | 8 (40) | 5 (31) |
| Days with alcohol, % | 0 [0–30] | 0 [0–18] |
| Drinks per day | 0.0 [0.0–0.4] | 0.0 [0.0–0.3] |
| Time of last drink, hh:mm† | 18:40 [18:10–19:49] | 18:00 [17:40–19:30] |
| **Caffeine** |  |  |
| Had caffeine on ≥1 day, n (%) | 13 (65) | 11 (69) |
| Days with caffeine, % | 100 [0–100] | 100 [0–100] |
| Caffeinated drinks per day | 1.4 [0.0–2.8] | 1.2 [0.0–3.0] |
| Time of last caffeinated drink, hh:mm† | 16:00 [15:25–17:00] | 15:25 [12:30–17:45] |
| **Sleep medication** |  |  |
| Took sleep medication on ≥1 night, n (%) | 12 (60) | 11 (69) |
| Nights with sleep medication, % | 100 [0–100] | 100 [0–100] |
| Medication type, n (%) |  |  |
| Analgesic | 5 (25) | 5 (31) |
| Melatonin | 2 (10) | 1 (6) |
| Z-drug | 3 (15) | 0 (0) |
| Benzodiazepine | 3 (15) | 2 (12) |
| Sedating antidepressant | 6 (30) | 4 (25) |
| Antihistamine | 1 (5) | 3 (19) |
| Herbal or supplement | 3 (15) | 3 (19) |
| Other | 1 (5) | 0 (0) |
| Only participants who completed all seven evening diaries at a timepoint are included. Values are median [IQR] across participants unless shown as n (%); each participant's seven diaries were first summarised as a mean per day, % of days, or median clock time. † Among participants who reported that behaviour on at least one day (n in the first row of the section). One alcoholic drink = 12 oz beer, 5 oz wine or 1.5 oz spirits (≈14 g ethanol, ≈1.75 UK units). Medication types are not mutually exclusive. | | |

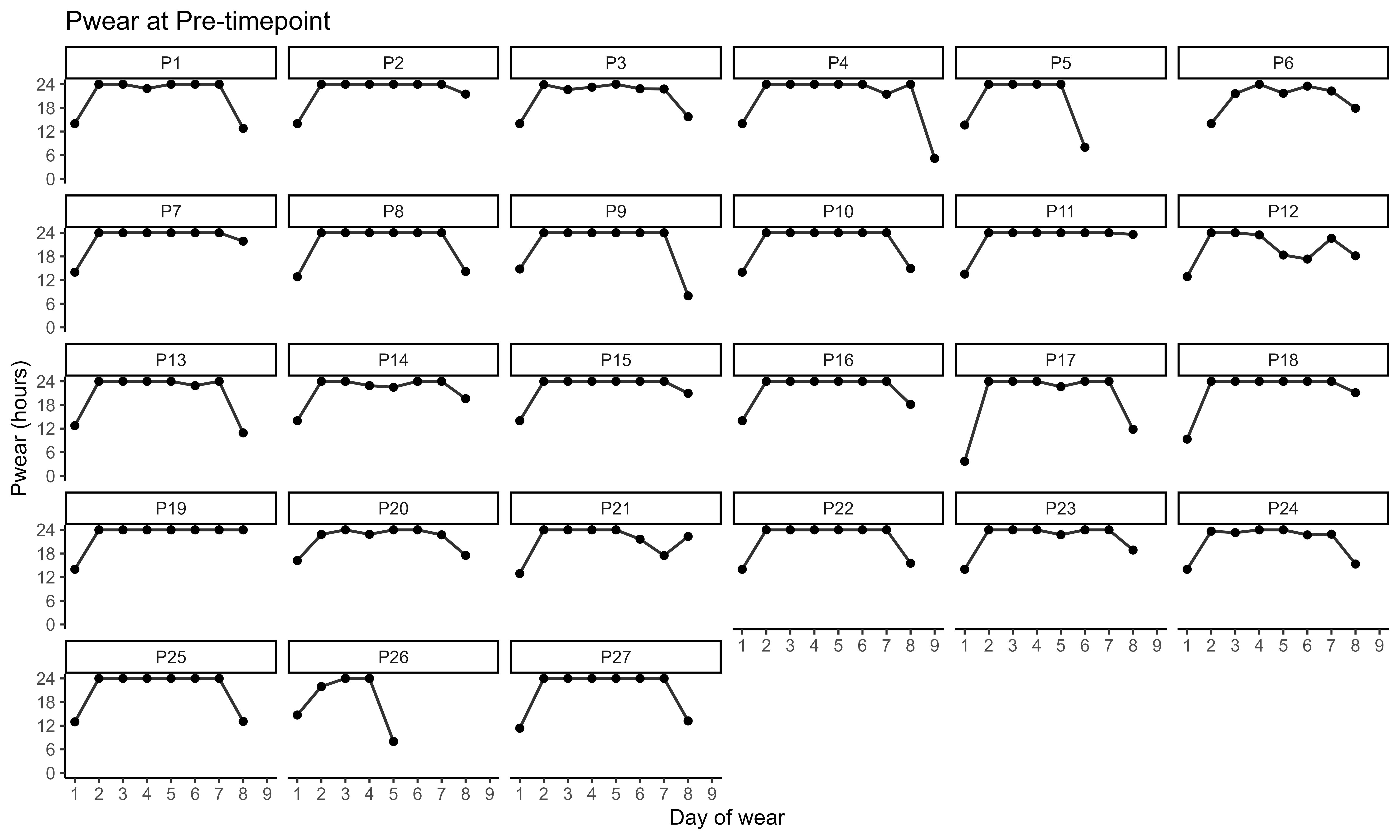

Supplementary Figure 1. Proportion of wear (pwear) extracted from the GENEActiv accelerometer device at the pre-intervention timepoint. Days have been filtered based on self-reported days of wear, and include participants supplied with the dual-wavelength lamp.

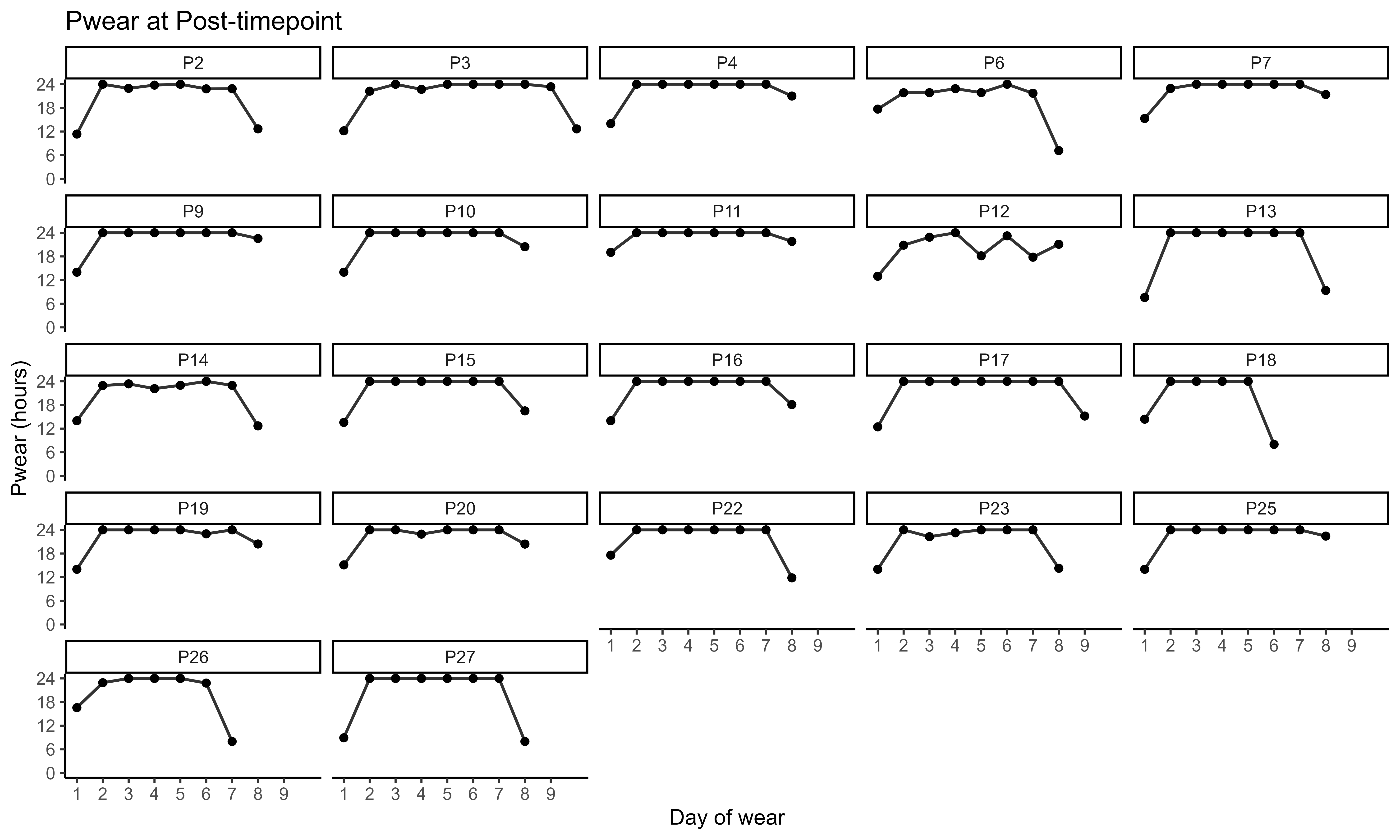

Supplementary Figure 2. Proportion of wear (pwear) extracted from the GENEActiv accelerometer device at the post-intervention timepoint. Days have been filtered based on self-reported days of wear, and include participants supplied with the dual-wavelength lamp.

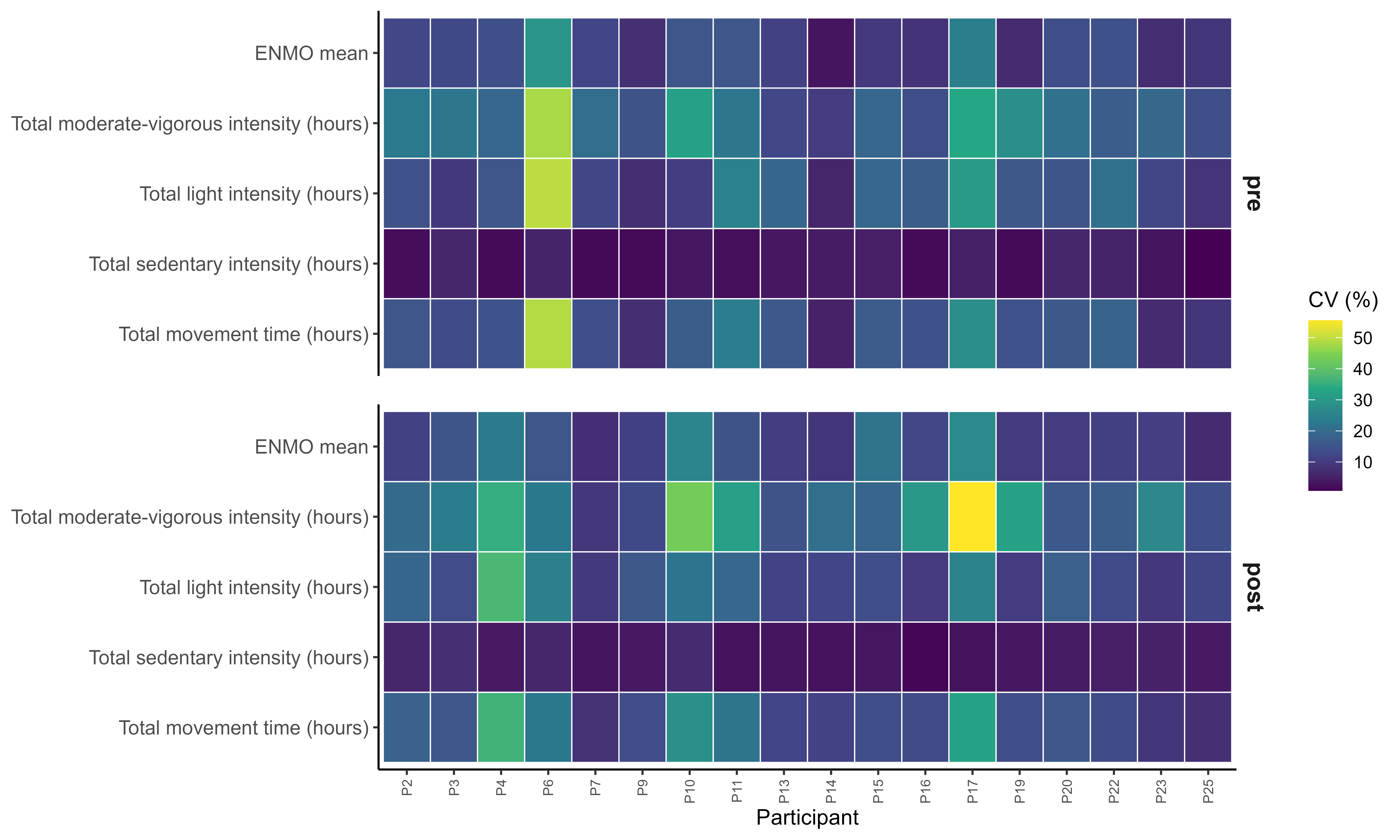

Supplementary Figure 3. Heatmap coefficient variation (CV) for the GENEActiv accelerometer metrics. The top panel represents values from the pre-intervention timepoint, and the bottom panel at the post-intervention time point. Plot is colour coded by the magnitude of CV %. Records have been filtered to include 4 or more complete days of wear (≥16 hours) including a weekend day. Calculated for participants present at both time points.

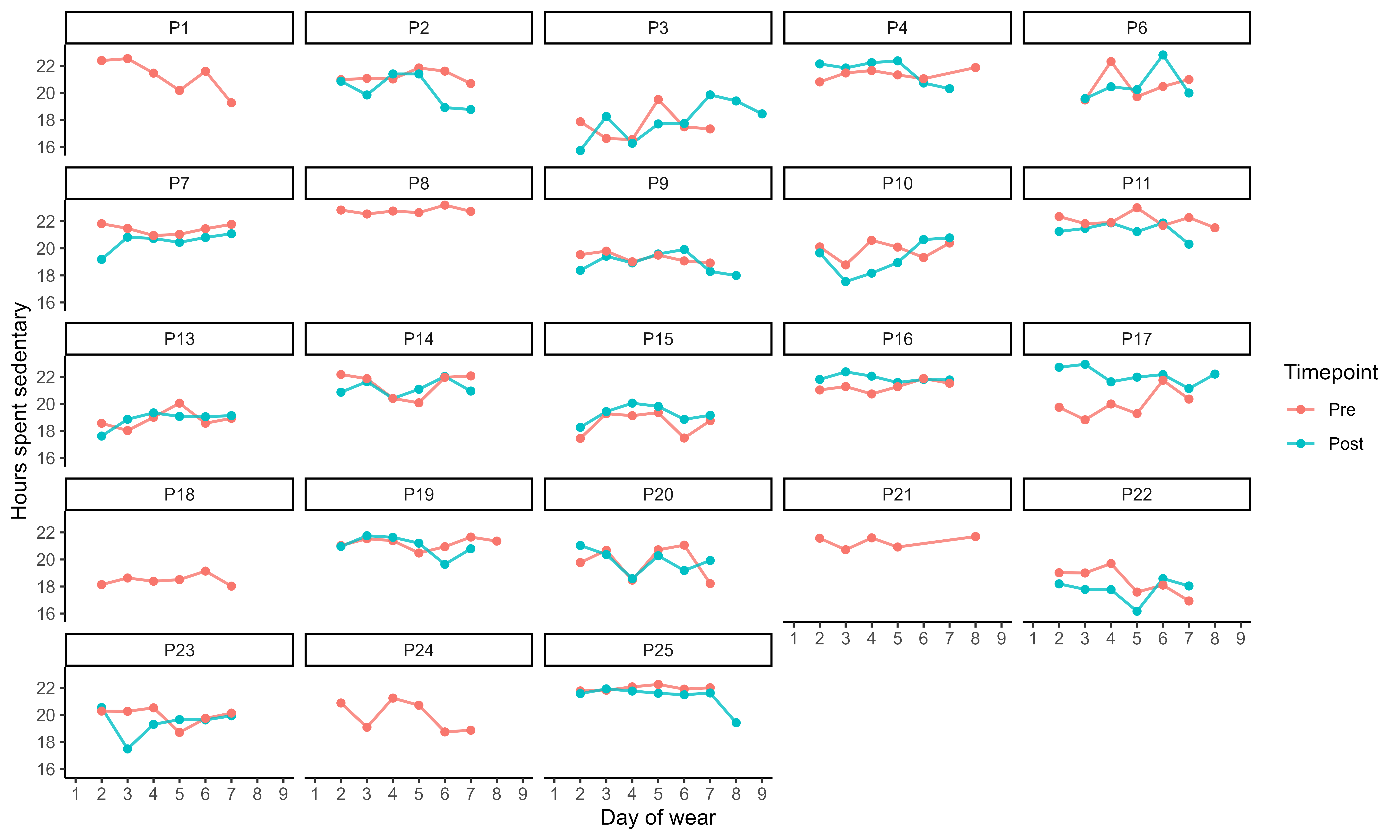

Supplementary Figure 4. Time spent sedentary at pre-intervention (red) and post-intervention (blue) time points. Sedentary threshold used was <45 mg as extracted from the GENEActiv accelerometer device. Days have been filtered based on self-reported days of wear and have been filtered to include 4 or more complete days of wear (≥16 hours) including a weekend day.

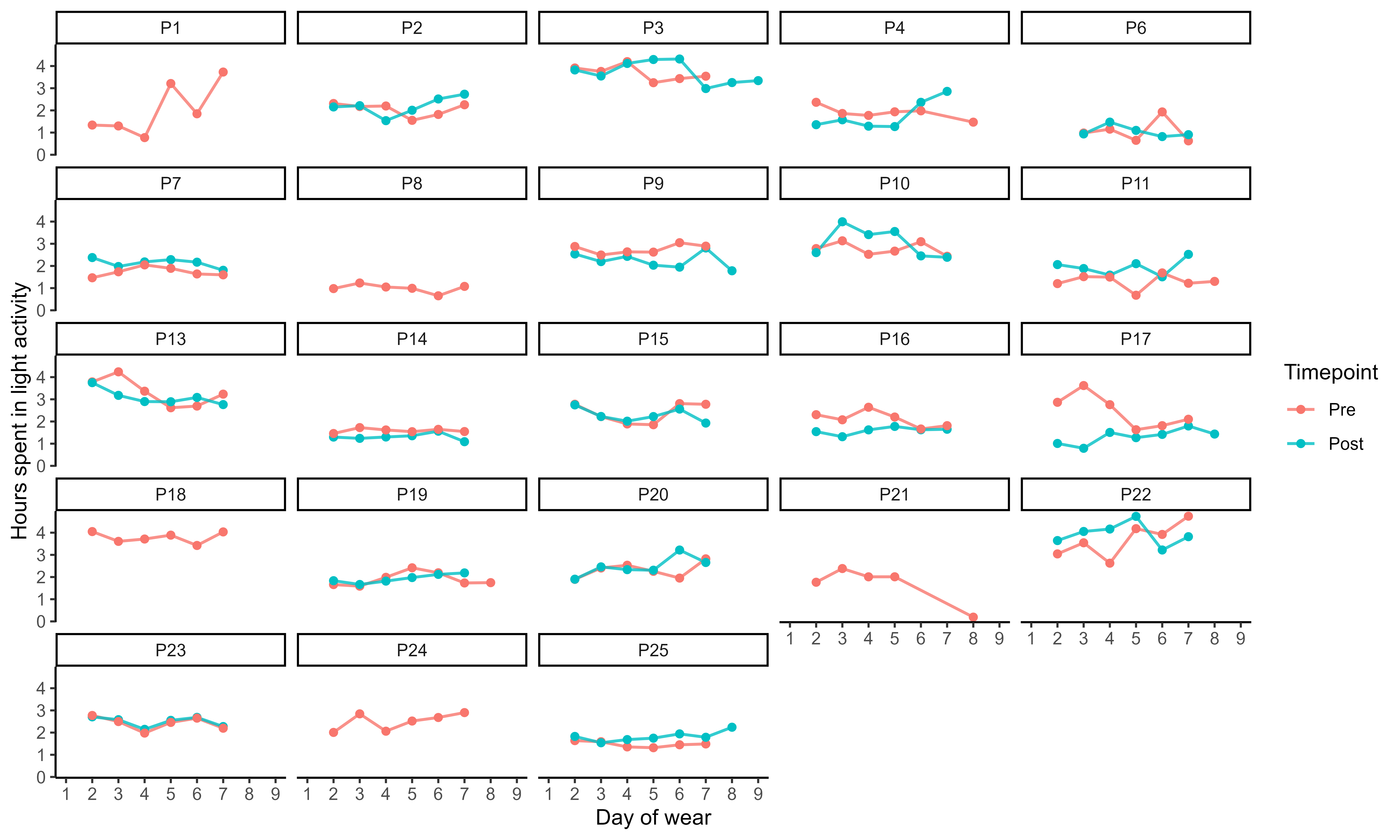

Supplementary Figure 5. Time spent in light intensity per day at pre-intervention (red) and post-intervention (blue) timepoints. Light intensity threshold used was 45-99 mg as extracted from the GENEActiv accelerometer device. Days have been filtered based on self-reported days of wear and have been filtered to include 4 or more complete days of wear (≥16 hours) including a weekend day.

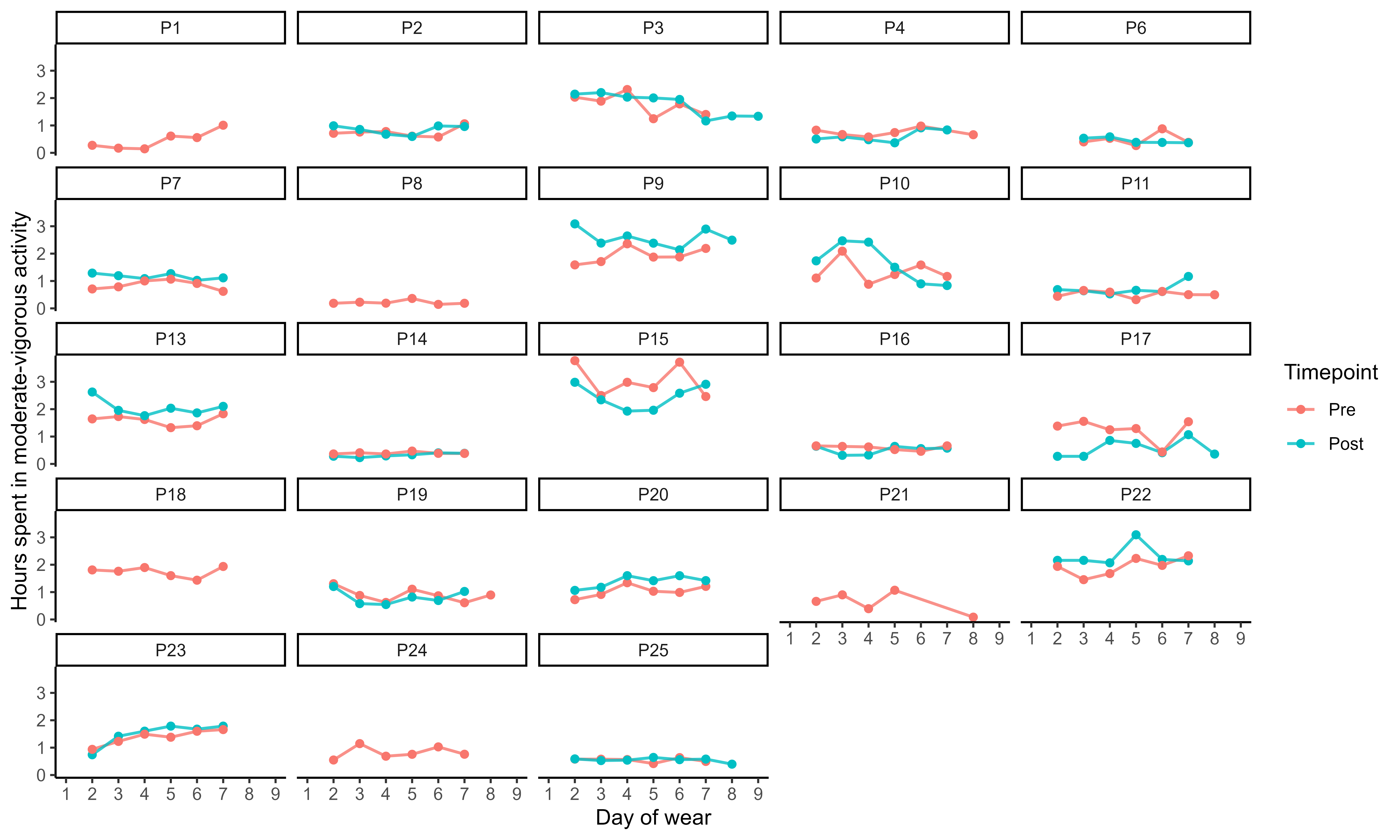

Supplementary Figure 6. Time spent in moderate-vigorous intensity movement per day at pre-intervention (red) and post-intervention (blue) timepoints. Moderate-vigorous threshold used was ≥100 mg as extracted from the GENEActiv accelerometer device. Days have been filtered based on self-reported days of wear and have been filtered to include 4 or more complete days of wear (≥16 hours) including a weekend day.

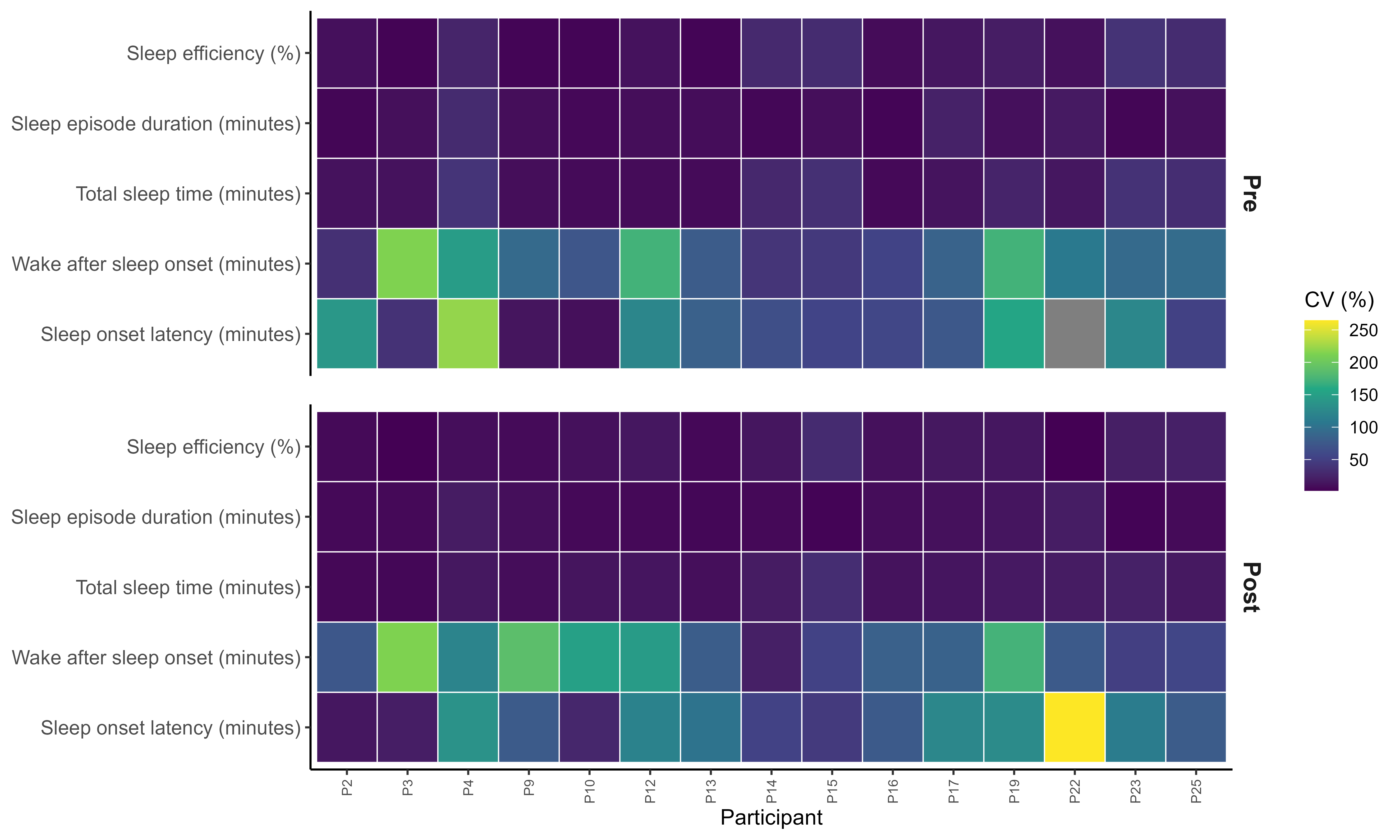

Supplementary Figure 7. Heatmap coefficient variation (CV) for metrics from the sleep diary entries. The top panel represents values from the pre-intervention timepoint, and the bottom panel at the post-intervention timepoint. Plot is colour coded by the magnitude of CV %. Based on participants present at both timepoints.

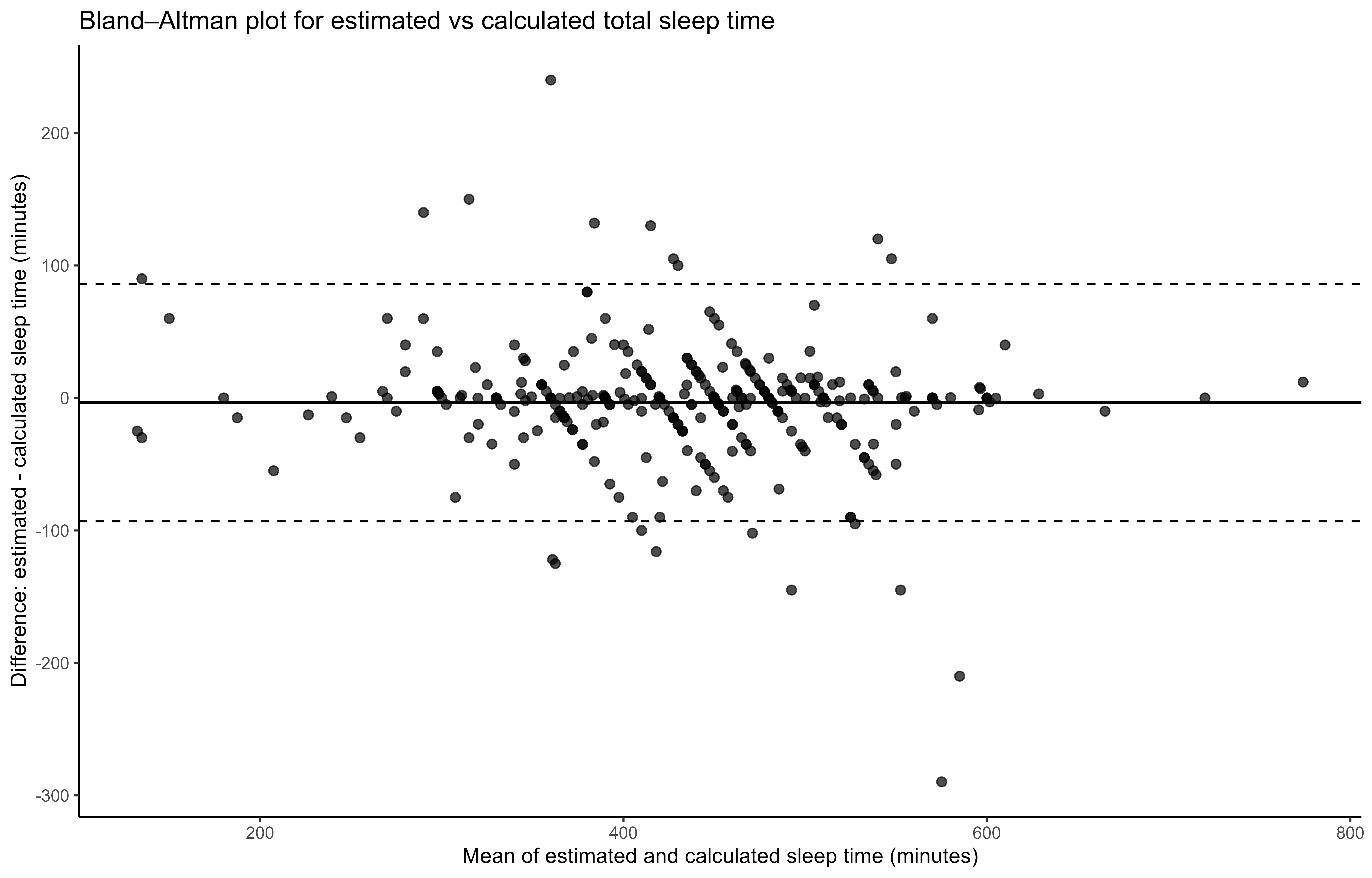

Supplementary Figure 8. Bland-Altman plot between participant estimated total sleep time (TST; minutes) and researcher calculated TST. TST was calculated by subtracting wakefulness after sleep onset from the period between when the participant reported falling asleep and the final awakening. The middle solid line represents the mean difference between the times, upper dashed line represents mean difference + 1.96 × SD (standard deviation) and the lower dashed line the mean difference − 1.96 × SD. Each point represents a completed sleep diary, thus participants contribute multiple points. A positive difference means the participant-estimated sleep time is higher than calculated sleep time, and a negative difference means participant-estimated sleep time is lower than calculated sleep time. Based on all available sleep diaries including those from dual-wavelength lamp users.

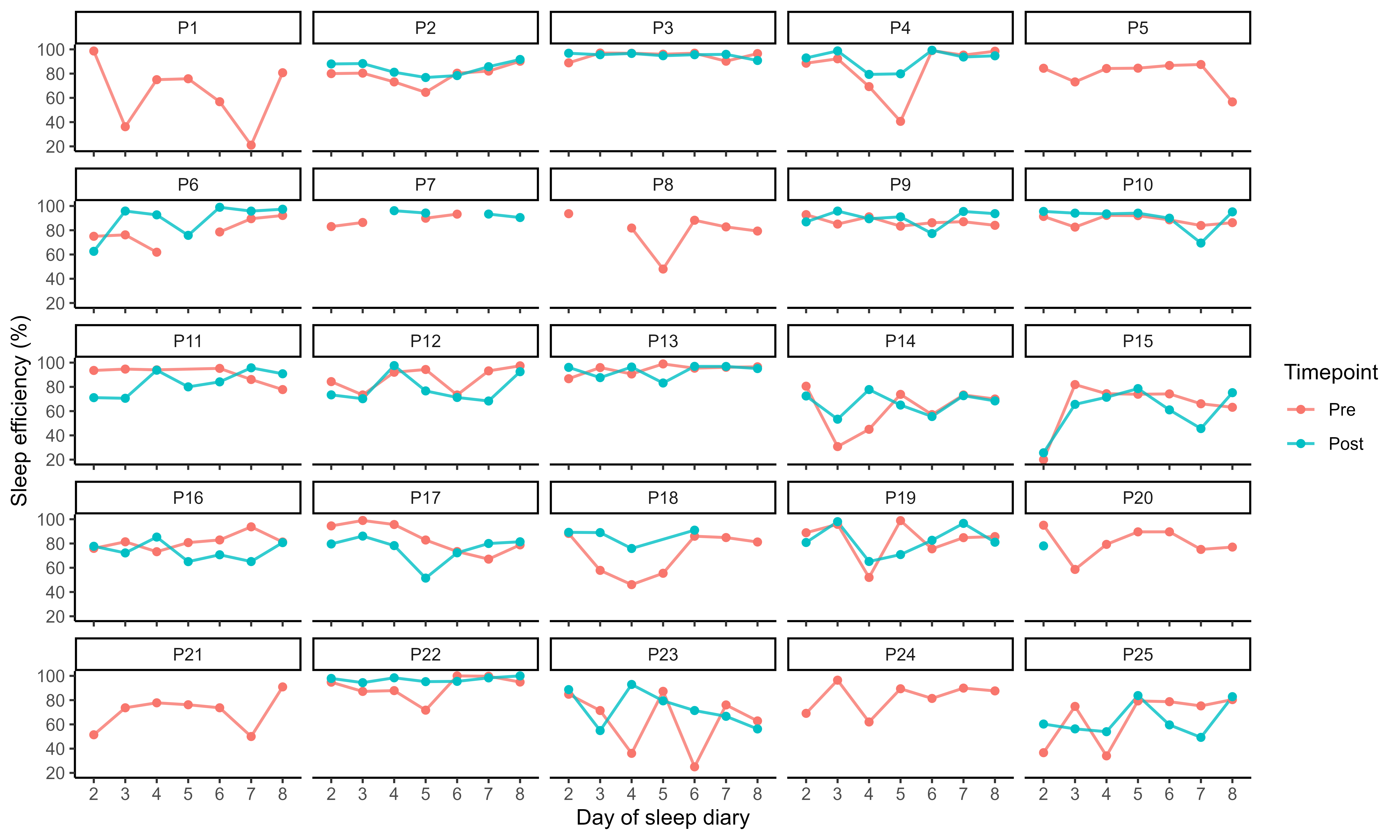

Supplementary Figure 9. Calculated sleep efficiency (SE) at pre-intervention (red) and post-intervention (blue) timepoint. SE was calculated by dividing the total sleep time by the total duration sleep episode and then multiplying by 100 to achieve a percentage score.

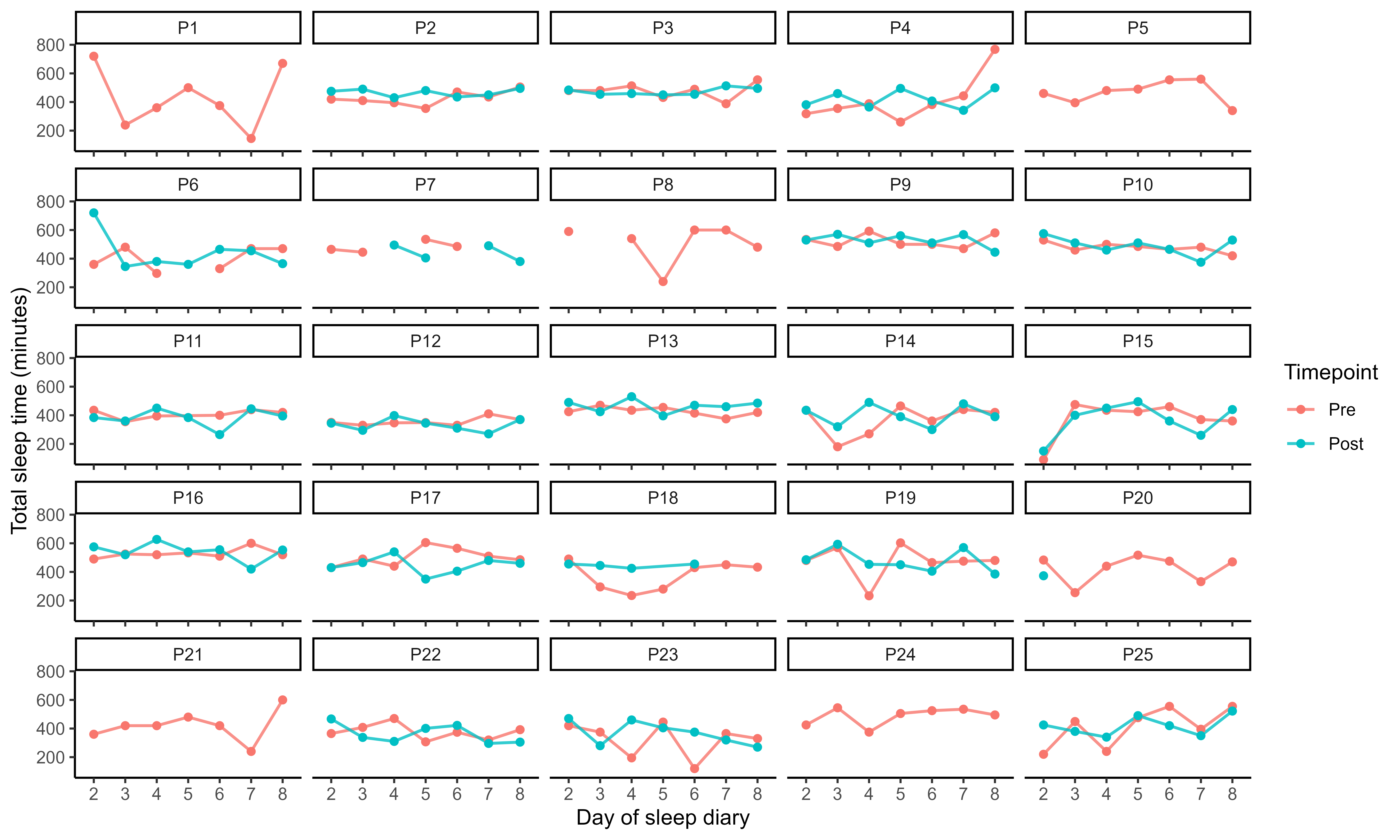

Supplementary Figure 10. Calculated total sleep time (minutes) at pre-intervention (red) and post-intervention (blue) timepoint. Total sleep time was calculated by subtracting wakefulness after sleep onset from the period between when the participant reported falling asleep and the final awakening
